# CueCut: Non-Generative Event-Based Retrieval for Efficient Clinical Information Extraction from Longitudinal Health Records

**DOI:** 10.64898/2026.12.16.26369860

**Authors:** Amir Rouhollahi, Ali Homaei, Edoardo Zancanaro, Shahab Masoumi, Sary Aranki, Borami Shin, Farhad R. Nezami

## Abstract

**Background:** Extracting information from longitudinal electronic health records (EHRs) remains challenging. Conventional retrieval relies on fixed-size text chunks, while large language models (LLMs) repeatedly reprocess extensive documentation at substantial cost. We developed CueCut, a non-generative retriever that converts clinical narratives into structured, dated events for repeated retrieval without generative inference.

**Objective:** To evaluate the accuracy, reliability, and computational efficiency of event-based retrieval against LLM-based approaches.

**Methods:** We compared CueCut with four locally hosted LLMs (MedGemma, GPT-OSS, Inkling 2 Mini, Muse Glimmer 30B; two added post hoc) on 694 predefined questions about 100 coronary artery bypass grafting patients. LLMs read whole records (original or relaxed limits) or BM25-retrieved passages. Primary endpoint: yield, the proportion of all scheduled questions answered correctly (failures count as incorrect). References came from structured clinical records, supplemented by physician review of 30 patients (two readers each; 11 of 222 questions with unresolved disagreement excluded).

**Results:** CueCut achieved a yield of 92.2% (89.1–95.1%) without operational failures, versus 75.5–81.4% for the LLMs under original settings. With relaxed limits, CueCut remained higher than MedGemma, GPT-OSS, and Muse Glimmer 30B by 12.1, 4.3, and 6.1 points, but did not differ detectably from Inkling 2 Mini (91.5%; difference 0.7, patient-clustered 95% CI –4.1 to 5.9) or with retrieval (92.4%). CueCut needed 3.4 seconds per correct answer, 8.5 to 10.6 times less than Inkling 2 Mini. Against physician references (210 questions), yield was 91.9% for CueCut and 95.2% for relaxed Inkling 2 Mini. In an exploratory 20-note MIMIC-IV test, the systems mostly abstained.

**Conclusions:** In this single-registry, descriptive evaluation, structured event-level indexing offered a computationally efficient and operationally reliable alternative (no failures on 694 questions) to repeated generative reasoning for predefined clinical information extraction. It is a potential foundation for scalable, local EHR analysis and automated registry construction. Multicenter validation is warranted.

**Summary table:** *What was already known on the topic:*

- General language models can read whole clinical records, but their limits with long inputs and instruction following are documented.[1, 2]
- Retrieval usually splits text into fixed-size chunks; finer units such as language-model-generated propositions have been proposed.[3]
- Event-centric retrieval for temporal questions[4] and clinical event graphs[5] have been proposed, but we are not aware of a direct comparison with whole-record readers that reports accuracy and answer availability together.

*What this study added to our knowledge:*

- On 694 fixed CABG questions about 100 patients, CueCut had no operational failures: yield 92.2% (patient-clustered 95% CI, 89.1–95.1), against 75.5–81.4% for four readers under the original settings (38 to 165 failures each).
- With relaxed limits CueCut stayed ahead of MedGemma (12.1; 7.3 to 17.1), GPT-OSS (4.3; 0.1 to 8.5), and Muse (6.1; 2.3 to 9.8), but not detectably Inkling 2 Mini (0.7; −4.1 to 5.9), nor with BM25 retrieval (−0.1; −3.3 to 2.9).
- CueCut needed 8.5 to 10.6 times less time per correct answer than Inkling (ratio of means over three configurations); the comparison is descriptive and single-registry (Section 4.1).

## 1. Introduction

Retrieval-augmented systems usually split notes from electronic health records (EHRs) into fixed-size chunks. Language models encode clinical knowledge[6, 7] and run in-house,[8, 9, 10, 11] but can fabricate content,[12] follow instructions inconsistently,[1] underuse long inputs,[2] and reason poorly about time across lengthy records.[13, 14] Registries ask many predefined questions about each patient, possibly again as records grow; rereading the record with a generative model for each question repeats work.

We study another retrieval unit, the atomic clinical event: a mention of an action, finding, state, or change of state placed on the patient’s timeline, following the i2b2 2012 and THYME event definitions [15, 16] with type, date, and an atomicity rule (one action at one time). CueCut, a non-generative System 1 retriever (an event index plus deterministic query rules), decomposes each record once, with a non-generative encoder, into such events and answers predefined questions from this index without generating text. “System 1” labels fast, single-pass processing in Kahneman’s sense, [17] not a cognitive claim.

Retrieval-augmented generation [18] has been applied clinically [19] over fixed-size text chunks, which carry no event type or date; Dense X Retrieval used language-model-generated propositions as a finer unit, [3] event-centric retrieval with time anchors addresses general temporal questions, [4] and event graphs target clinical event-relation verification; [5] whole-record readers need no index but repeat the full reading for every question. CueCut’s events are extracted once and questions are answered by lookup. Temporal extraction has benchmarks [20] and transformer approaches, [21] but clinical question-answering benchmarks [22, 23, 24, 25, 26] do not, to our knowledge, evaluate predefined temporal queries in a registry-linked surgical cohort. Coronary artery bypass grafting (CABG) registries use prespecified abstraction definitions whose validity has been studied. [27, 28]

We tested whether, for predefined clinical information extraction tasks, structured event-level indexing offers a computationally efficient alternative to repeated generative reasoning over longitudinal medical records. We used the same predefined CABG questions, comparing CueCut with readers given complete records or retrieved passages; the BM25 arm is itself a fixed-size-chunk arm.

## 2. Materials and methods

### 2.1. Design, cohort, and training provenance

We conducted a paired retrospective comparison on 100 patients, selected by a pre-specified ranking using no outcome, label, or model response, from a single-network CABG registry linked to institutional notes. Each system received the same record and 694 questions in two overlapping sets: 400 record questions (four per patient) and 294 longitudinal questions (up to eight per patient; 99 patients).

Training overlap. CueCut’s event and time models start from checkpoints trained on public MTSamples and synthetic notes, then were fine-tuned on 185 expert-labelled CABG note bundles from the registry’s development split; its three query rules came from development errors. The 100 study patients came from a 300-patient archived evaluation sample and contributed to none of this. The final configuration was run once on the 300-patient archived sample and the aggregate seen before this study was designed, so the cohort is reused (Supplement S5).

### 2.2. Reference standard and questions

Record questions ask for the CABG date, admission date, discharge date, and length of stay of the CABG admission. Longitudinal questions concern the order, timing, and counts of stays and of echocardiography and catheterization events. References came from structured data only, never note text or model output: surgery and admission dates from the registry abstraction, corroborated by administrative admission-discharge-transfer (ADT) records; discharge date from ADT; length of stay by subtraction; longitudinal answers from structured tables. The scorer requires an exact date or integer; null is an abstention, unparseable output invalid. In the 300-patient archived sample the registry value was in the complete record for 99.7% to 100% of record questions but in the single selected summary note for 93.3% to 97.0%.

### 2.3. Clinician reference

Thirty patients were drawn outcome-blind by a pre-specified ranking; their 222 questions (120 record, 102 longitudinal) were relabelled by three physician readers, each patient independently by two. Readers saw the dated record, not model or registry answers. Matching answers are final (210 of 222). Disagreements (12) went to the designated third physician reader, who settled one (a null answer); the other 11 had no third-physician adjudication before submission (no physician time remained) and are excluded. Null clinician answers are not scored. Sensitivity sets resolved every disagreement with one reader’s own answer. The unchanged scorer was re-applied to the archived predictions (original configuration for all readers, all three for the added readers), using the clinician value and, on the same questions, the registry value as key. Intervals follow the Uncertainty subsection; Cohen kappa is descriptive.

### 2.4. Systems

Figure 1 gives the design. CueCut consists of three event and time models, three study-specific prediction-head models, a tokenizer, an index, and deterministic query rules; it generates no text. Its encoders are XLM-RoBERTa-large models (1.68 B parameters; 1.72 B with the heads), held in FP32. The readers are general models run locally from pinned 4-bit GGUF files in llama.cpp at temperature 0, on one NVIDIA RTX 6000 Ada GPU (48 GB; Supplement S1) used by all arms, each given the complete record (or, in the retrieval arm, retrieved passages): MedGemma[29] (27 B parameters), GPT-OSS 20B[30] (a mixture of experts with about 21 B parameters), and, added post hoc after the first results were known, Inkling 2 Mini (Thinking Machines Lab; a looped mixture-of-experts transformer) and Muse Glimmer 30B (Meta Superintelligence Lab). Two planned readers (Mistral Small 3.2 24B, Llama 3.3 70B) did not complete (Supplement S2).

**Figure 1:**
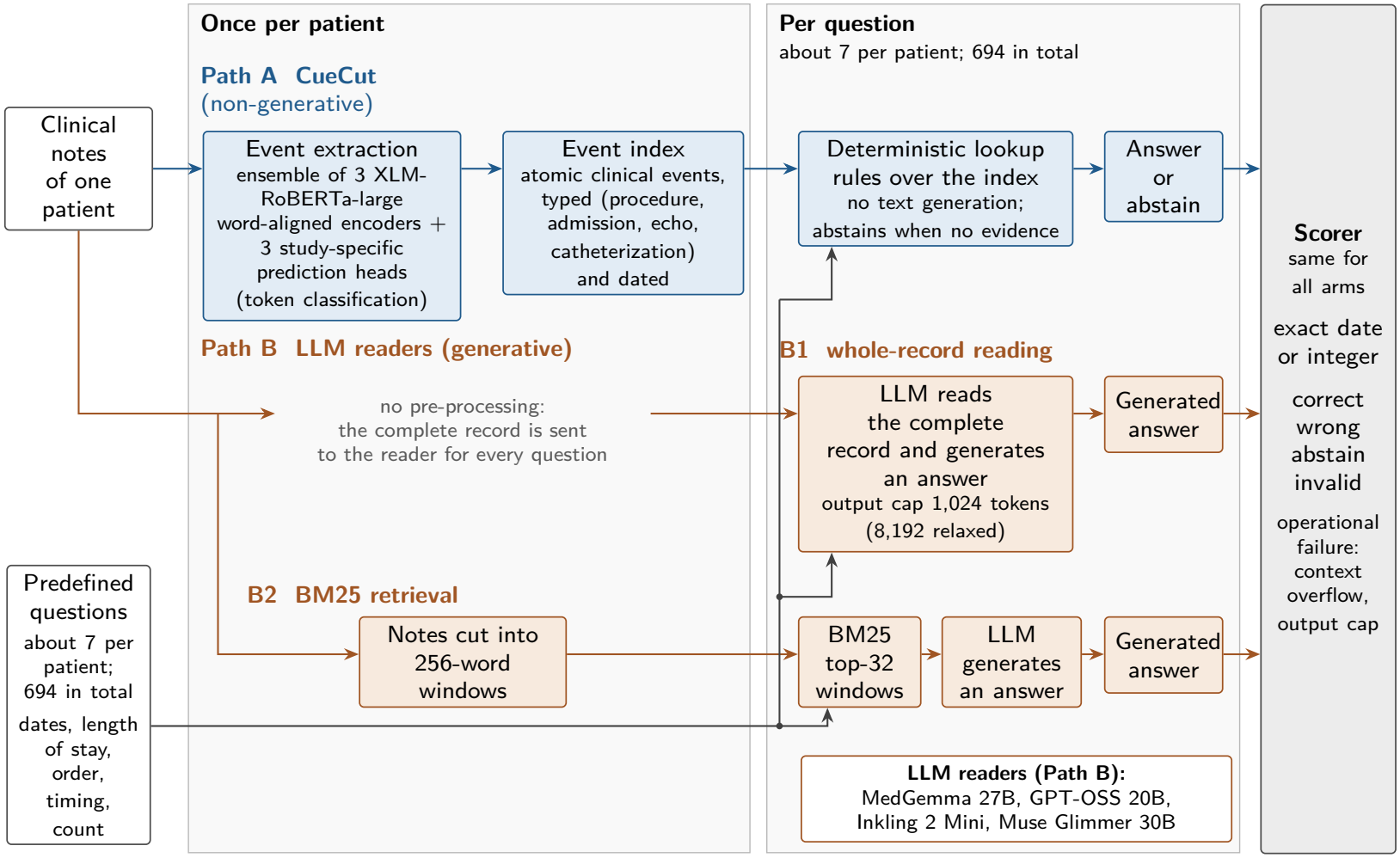
Study design. The clinical notes of one patient enter three processing paths. In path A (CueCut, non-generative), an ensemble of three XLM-RoBERTa-large word-aligned encoders with three study-specific prediction heads extracts atomic clinical events (typed and dated) once per patient and stores them in an event index; each predefined question is then answered by deterministic lookup rules over the index, with abstention when no evidence is found, and no text is generated. In path B, a large language model reader generates an answer for every question, either from the complete record (B1, whole-record reading; output cap 1,024 tokens, 8,192 in the relaxed setting) or from the 32 highest-ranked 256-word windows returned by BM25 (B2). The four readers were MedGemma 27B, GPT-OSS 20B, Inkling 2 Mini and Muse Glimmer 30B. All arms received the same 694 predefined questions and were scored by the same scorer (exact date or integer; correct, wrong, abstain or invalid; operational failures such as context overflow or output cap recorded separately).

### 2.5. Reader settings

Each reader received the complete record under a pre-specified admission rule: the prompt had to fit the 131,072-token context window after an 8,192-token input reserve, and output was capped at 1,024 tokens. Each question had one 300-second deadline and one attempt, with no retry, truncation, chunking, or fallback. The two added readers needed a newer pinned llama.cpp build (v1.1.0), because the original build predates their architectures; server flags were unchanged, and temperature stayed 0 (Supplement S1).

### 2.6. Reader sensitivity analysis

After the primary results were locked, under a protocol written beforehand, we re-ran only the operational-failure rows (MedGemma 38, GPT-OSS 112, Inkling 165, Muse 92) with an 8,192-token output cap, a 900-second deadline, and one retry after a transport error or timeout. Context-overflow rows were resubmitted unchanged; other rows were not re-run.

### 2.7. Retrieval-augmented reader arm

All four readers also ran a retrieval arm: notes were cut into 256-word windows (stride 224), ranked by Okapi BM25[31] against the question text alone, and the top 32 went to the reader in record order, overlaps merged. Settings were fixed a priori (Supplement S11).

### 2.8. Denominators and endpoints

The scorer labels a scored output (a valid answer or explicit abstention) correct, wrong, abstain, or invalid. An operational failure (no usable output) is not scored and never converted into an abstention or wrong answer. Conditional accuracy (correct divided by scored outputs, a system-dependent subset) is secondary. Yield is correct divided by all 694 scheduled questions, so failures count as not correct; it is the primary endpoint, fixed before the runs although no hypothesis or test was prespecified, and the only measure with one denominator for all systems. A patient-averaged version, not prespecified, is secondary (Supplement S8).

### 2.9. Uncertainty

All system estimates (yield, conditional accuracy, patient-averaged yield) and paired differences (CueCut minus each reader configuration) carry 95% percentile intervals from one patient-clustered bootstrap: the 100 patients were resampled with replacement 10,000 times, all of a patient’s questions together, with the same patients for every system; the clinician subset resampled its 30 patients likewise. Wilson intervals (questions treated as independent) are used only for single-proportion descriptive rates (operational failures, abstentions, reader–registry agreement) and are labelled where shown. Descriptive exact McNemar tests, which ignore clustering, are in the Supplement; no multiplicity adjustment was made. Resource outcomes are descriptive. CueCut’s time per patient sums event extraction (including tokenization), the study-level encoder pass, indexing, and answering; the readers’ time sums per-question request wall time, including the context-admission check; one-time loads and server starts and BM25 retrieval time (8 to 10 ms per question) are excluded. The amortization projection (Supplement S16) is post hoc and descriptive. No study protocol was registered or published separately, and there was no patient or public involvement.

### 2.10. Ethics and governance

The retrospective study was approved by the Mass General Brigham Institutional Review Board (protocol 2025P002507) with a waiver of informed consent. Physician relabelling used identified records under this protocol on institutional storage; the three physician readers are authors. Identifiable notes were processed only on local servers. A small post hoc MIMIC-IV evaluation[32, 33] (negative) is in Supplement S3. Reporting follows the TRIPOD-LLM guideline[34] (checklist supplied separately).

## 3. Results

### 3.1. Cohort flow and run status

There were 3,470 rows (5 systems, 694 each): 3,063 scored outputs and 407 operational failures. CueCut completed all scheduled queries without observed operational failures, although it could abstain when insufficient evidence was available.

### 3.2. Primary endpoint across reader configurations

Yield over all 694 questions was 640/694 (92.22%; patient-clustered 95% CI, 89.1–95.1) for CueCut (Table 1, Fig. 2). Under the original settings the readers’ yields were 75.50% to 81.41% and CueCut’s paired advantage excluded 0 against each (10.8 to 16.7 points). With relaxed limits it excluded 0 against MedGemma, GPT-OSS, and Muse (12.1, 4.3, and 6.1 points; GPT-OSS lower bound 0.1) but not Inkling (0.7; −4.1 to 5.9); with BM25 retrieval, against the same three (13.5, 5.5, and 8.8) but not Inkling (−0.1; −3.3 to 2.9).

**Figure 2:**
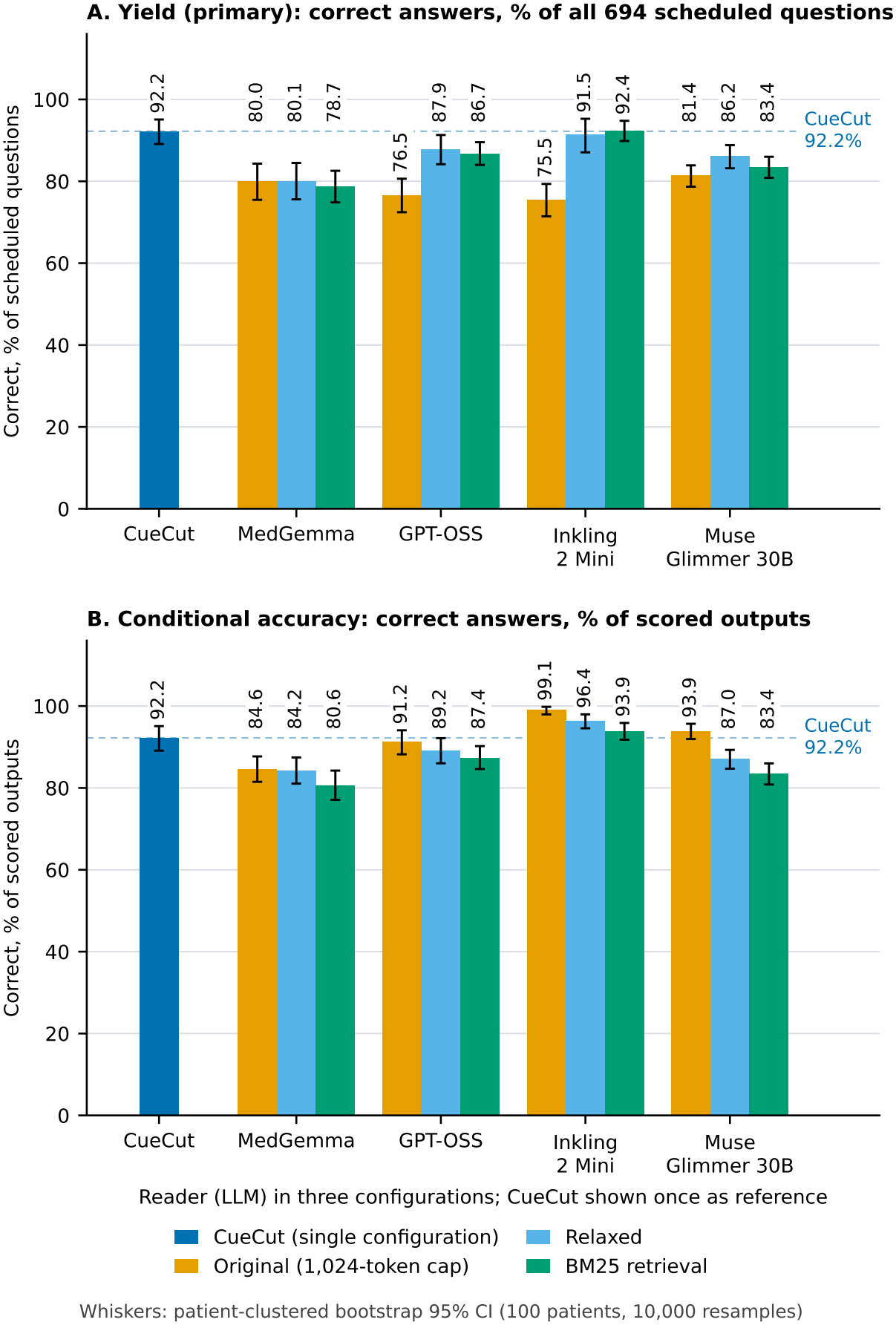
Comparison of CueCut with four readers over all 694 questions. Panel A: yield (correct answers over all scheduled questions; primary). Panel B: conditional accuracy (correct answers over the system’s own scored outputs). CueCut is shown once (blue bar; the dashed line marks its 92.2%), and each reader under the original settings (1,024-token output cap), relaxed limits, and BM25 retrieval. Whiskers are patient-clustered bootstrap 95% CIs. Conditional accuracy is highest for Inkling 2 Mini, which also lost the most questions to operational failure under the original settings; the corresponding values and differences are in Table 1 and Supplement S6–S14.

**Table 1.** Principal comparison. Yield (correct answers over all 694 scheduled questions), operational failures, and CueCut’s paired yield advantage in percentage points (positive favours CueCut) for each reader under three configurations: the original settings (1,024-token output cap), relaxed limits (failed rows re-run with an 8,192-token cap, 900-s deadline, and one retry), and BM25 retrieval. Intervals are patient-clustered bootstrap 95% CIs. Inkling = Inkling 2 Mini; Muse = Muse Glimmer 30B. Yield by question set, time, and tokens per report are in Supplement S14.

| Reader | Arm | Failures | Yield (CI) | CueCut advantage (CI) |
|---|---|---|---|---|
| CueCut | – | 0 | 92.2% (89.1–95.1) | – |
| MedGemma | Original | 38 | 80.0% (75.5–84.3) | 12.2 (7.5 to 17.2) |
|  | Relaxed | 34 | 80.1% (75.6–84.5) | 12.1 (7.3 to 17.1) |
|  | BM25 | 17 | 78.7% (74.9–82.6) | 13.5 (9.2 to 17.6) |
| GPT-OSS | Original | 112 | 76.5% (72.4–80.6) | 15.7 (11.2 to 20.0) |
|  | Relaxed | 10 | 87.9% (84.2–91.3) | 4.3 (0.1 to 8.5) |
|  | BM25 | 5 | 86.7% (84.0–89.6) | 5.5 (2.2 to 8.6) |
| Inkling | Original | 165 | 75.5% (71.4–79.4) | 16.7 (12.0 to 21.5) |
|  | Relaxed | 35 | 91.5% (87.1–95.3) | 0.7 (−4.1 to 5.9) |
|  | BM25 | 11 | 92.4% (89.8–94.8) | −0.1 (−3.3 to 2.9) |
| Muse | Original | 92 | 81.4% (78.7–83.9) | 10.8 (7.3 to 14.3) |
|  | Relaxed | 7 | 86.2% (83.2–88.8) | 6.1 (2.3 to 9.8) |
|  | BM25 | 0 | 83.4% (80.8–86.0) | 8.8 (5.4 to 12.0) |

### 3.3. Scorer categories and operational failures

Table 2 gives the scorer categories under the original settings. CueCut abstained on 9 of 694 questions (1.30%), the readers on 1 to 25. Of the 407 operational failures, 68 were context failures, 3 Inkling transport timeouts, and 336 cap/finish failures (MedGemma 11, GPT-OSS 105, Inkling 135, Muse 85). Relaxing the settings recovered 4 of 11 MedGemma, 102 of 105 GPT-OSS, 130 of 138 Inkling, and all 85 Muse cap/finish failures (Supplement S7); 18 rows stayed unfinished and all context failures remained.

**Table 2.** Scorer categories for the 694 questions per system under the original settings: scored outputs (correct, wrong, abstain, scorer-invalid), operational failures (no usable output), yield, and conditional accuracy (correct over scored outputs). Patient-clustered bootstrap 95% CIs for yield and conditional accuracy; Wilson 95% CIs (unclustered, single proportions) for operational failures. Inkling = Inkling 2 Mini; Muse = Muse Glimmer 30B.

| System | Scored outputs | Correct | Wrong | Abstain | Scorer-invalid | Opera-tional failures | Yield: correct/694 (primary) | Condi-tional accuracy: correct/scored |
|---|---|---|---|---|---|---|---|---|
| CueCut | 694 | 640 | 45 | 9 | 0 | 0 | 92.22% (89.1–95.1) | 92.22% (89.1–95.1) |
| MedGemma | 656 | 555 | 67 | 25 | 9 | 38 (5.48%; 4.0–7.4) | 79.97% (75.5–84.3) | 84.60% (81.5–87.7) |
| GPT-OSS | 582 | 531 | 47 | 4 | 0 | 112 (16.14%; 13.6–19.1) | 76.51% (72.4–80.6) | 91.24% (88.2–94.1) |
| Inkling | 529 | 524 | 4 | 1 | 0 | 165 (23.78%; 20.8–27.1) | 75.50% (71.4–79.4) | 99.05% (98.0–99.8) |
| Muse | 602 | 565 | 13 | 24 | 0 | 92 (13.26%; 10.9–16.0) | 81.41% (78.7–83.9) | 93.85% (91.9–95.7) |

By question set (Supplement S14), MedGemma was much less accurate on longitudinal (188/271, 69.37%) than record questions (367/385, 95.32%). On record questions CueCut’s advantage excluded 0 against GPT-OSS (5.8 points; 1.0–10.5) but not MedGemma (3.2; −1.5 to 8.3). Conditional accuracy differed from MedGemma (7.6 points; 4.0–11.2) but not from GPT-OSS (1.0; −2.9 to 4.8); against Inkling it was −6.8 (−10.0 to −3.8; negative: reader higher). Relaxed-limit and Muse differences are in Supplement S14.

### 3.4. Clinician reference

Physician readers agreed on 210 of 222 questions (94.6%, kappa 0.945). Of the 12 disagreements, the third physician reader settled one and 11 were excluded (Methods). The clinician reference therefore had an answer for 211 questions and matched the registry on 203 (96.2%; Wilson 92.7–98.1; 116/116 record, 87/95 longitudinal); 1 of the other 8 was a clinician null (unscored, leaving 210 covered) and 7 differed, all longitudinal (Supplement S13).

On the 210 covered questions (116 record, 94 longitudinal), yields were close under both references (Table 3, Fig. 3). Clinician minus registry yield was −1.4 points (−4.7 to 1.0) for CueCut, 0.0 for MedGemma, +0.5 for GPT-OSS, 0.0 to +1.0 for Inkling, and +0.5 to +2.9 for Muse. Under the clinician reference CueCut’s advantage over the original-settings readers was 7.6 to 15.2 points; with relaxed limits Inkling (95.2%) was nominally higher (−3.3; −9.1 to 2.4) and Muse did not differ (1.0; −6.2 to 7.8). Across the reader sensitivity sets its yield was 89.6–92.0%; in the reader 3 set the clinician-minus-registry difference, −4.1 points (−7.6 to −1.4), excluded 0 (Supplement S13).

**Figure 3:**
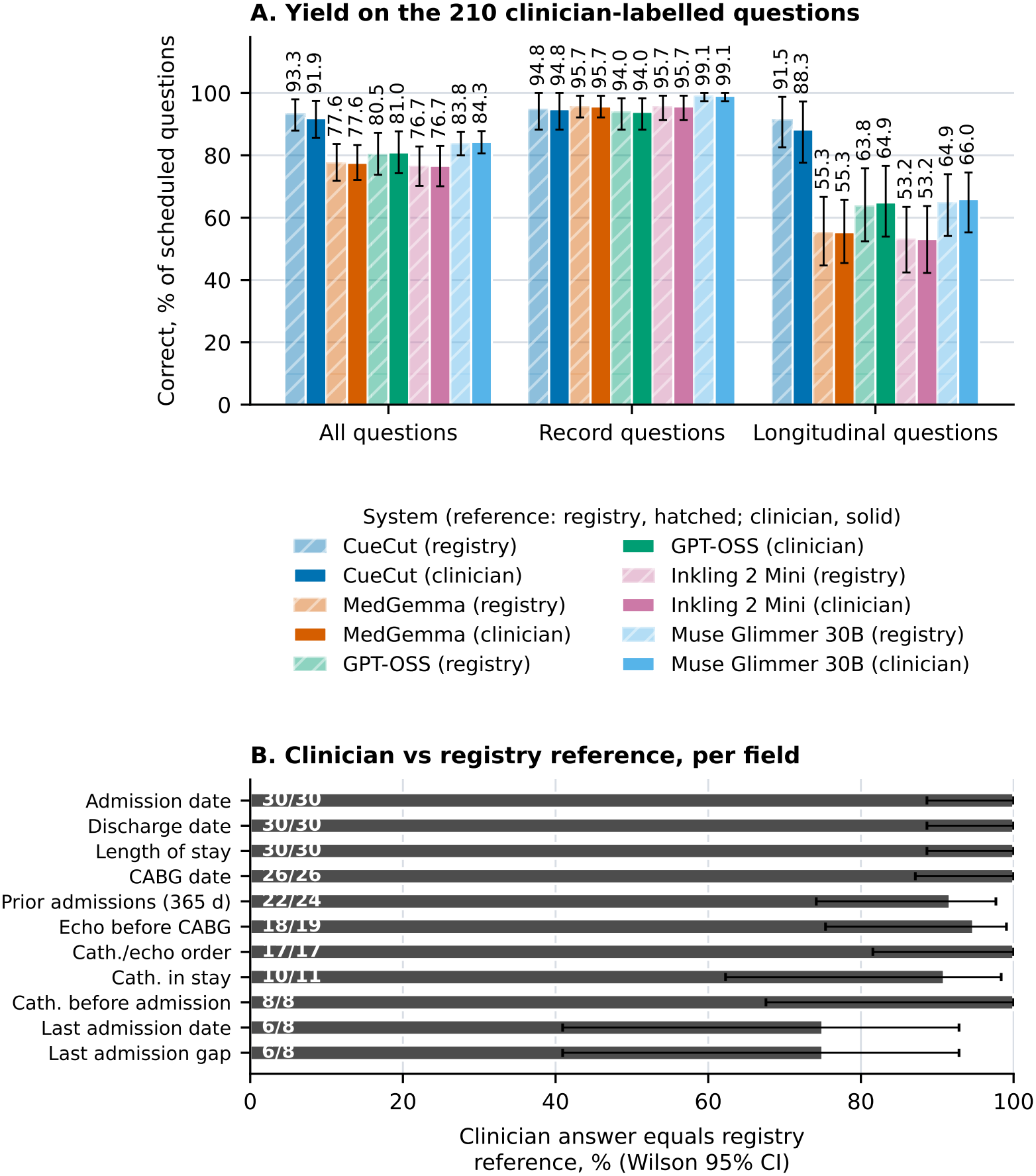
Clinician reference. Panel A: yield per system under the registry and the clinician reference on the 210 covered questions (11 disagreements without third-physician adjudication excluded; original settings, 1,024-token cap, for all readers), by question set, with patient-clustered bootstrap 95% CI whiskers. Panel B: proportion of clinician answers equal to the registry reference per field, with Wilson 95% CIs.

**Table 3.** Clinician reference: yield of the archived predictions on the 210 covered questions under the clinician and the registry reference (same questions), and CueCut’s paired yield advantage in percentage points; patient-clustered bootstrap 95% CIs. Original: 1,024-token cap, all four readers; relaxed and BM25: added readers only (MedGemma and GPT-OSS were rescored for the original configuration only). Conditional accuracy is in Supplement S13. Inkling = Inkling 2 Mini; Muse = Muse Glimmer 30B.

|  | Yield, % |  | CueCut advantage |  |
| System | Clinician | Registry | Clinician | Registry |
|---|---|---|---|---|
| CueCut | 91.9 (85.6–97.4) | 93.3 (87.9–98.0) | – | – |
| MedGemma | 77.6 (72.1–83.3) | 77.6 (71.8–83.6) | 14.3 (8.0 to 19.9) | 15.7 (9.3 to 22.3) |
| GPT-OSS | 81.0 (74.3–87.7) | 80.5 (73.8–87.2) | 11.0 (5.7 to 16.0) | 12.9 (7.1 to 18.6) |
| Inkling, original | 76.7 (70.1–83.0) | 76.7 (70.2–82.8) | 15.2 (9.2 to 21.4) | 16.7 (9.5 to 24.4) |
| Inkling, relaxed | 95.2 (88.9–99.5) | 95.2 (89.1–99.5) | −3.3 (−9.1 to 2.4) | −1.9 (−8.8 to 6.2) |
| Inkling, BM25 | 91.9 (87.2–96.4) | 91.0 (85.3–96.0) | 0.0 (−3.1 to 2.8) | 2.4 (−3.0 to 8.3) |
| Muse, original | 84.3 (80.6–87.8) | 83.8 (80.0–87.5) | 7.6 (1.9 to 13.2) | 9.5 (4.1 to 14.7) |
| Muse, relaxed | 91.0 (87.9–93.8) | 88.1 (83.8–92.0) | 1.0 (−6.2 to 7.8) | 5.2 (−0.5 to 11.1) |
| Muse, BM25 | 83.8 (79.4–88.3) | 83.3 (78.7–88.0) | 8.1 (3.9 to 12.0) | 10.0 (4.5 to 14.9) |

210 of 222 questions (30 patients) covered; 1 clinician null and 11 disagreements without a third-physician adjudication excluded.

### 3.5. Secondary patient-averaged endpoint

The patient-averaged yield (not pre-specified; original settings) was 92.9% (89.8–95.6) for CueCut, 81.6% (77.3–85.7) for MedGemma, 78.5% (74.6–82.3) for GPT-OSS, 76.2% (72.4–79.8) for Inkling, and 81.1% (78.4–83.6) for Muse. With relaxed limits CueCut’s advantage over GPT-OSS was 3.7 points (−0.2 to 7.6), including 0, whereas the question-level 4.3 (0.1 to 8.5) did not (Supplement S8).

### 3.6. Error profile

CueCut’s most frequent errors were length of stay (10 of 100) and prior admissions within 365 days (10 of 92) (Supplement S9).

### 3.7. Resource use

CueCut generated no tokens; the readers consumed 95k to 251k input tokens per report. CueCut was fastest: mean 21.7 s per patient (18.6–25.1), with readers taking 1.6 to 10.6 times as long per patient (every ratio CI excluding 1). Per correct answer (mean time divided by correct answers) it needed 3.40 s (2.92–3.92) against 6.2 to 36.2 s; those ratios of means, ranged over the three configurations, were 1.8 to 1.9 for GPT-OSS, 3.9 to 6.7 for MedGemma, 6.4 to 7.5 for Muse, and 8.5 to 10.6 for Inkling (Supplement S12). Estimated GPU energy (GPU wall time × 300 W board limit, an upper bound), not measured, scaled alike: 0.283 Wh per correct answer for CueCut against 2.41 to 3.02 for Inkling. A post hoc projection from measured mean timings (Supplement S16), assuming sequential uncached reader requests and an unchanged index cost, gives reader-to-CueCut compute-time ratios per patient (not per correct answer) of 1.6 to 10.6 at the study’s 6.94 questions per patient, 5.6 to 38 at 25, 11 to 76 at 50, and 22 to 152 at 100. Break-even was 0.7 to 4.5 questions: about 4.5 for GPT-OSS and 2 for MedGemma under the original settings, 0.7 to 0.9 for Inkling, 1.0 to 1.2 for Muse (Fig. S2).

### 3.8. Exploratory external length-of-stay test (negative result)

On 20 MIMIC-IV discharge summaries (exploratory; administrative references; Supplement S3), all three systems mostly abstained: CueCut and GPT-OSS on 20/20, and MedGemma on 14, with 3 correct and 3 wrong (the added readers were not run on MIMIC-IV).

## 4. Discussion

In this cohort, for these predefined CABG questions from one registry, structured event-level indexing offered a computationally efficient alternative to repeated generative reasoning over longitudinal medical records. CueCut had a yield of 92.2%, ahead of all four readers under the original settings (75.5% to 81.4%), no operational failures, and 1.8 to 10.6 times less time per correct answer than the readers (ratios of means). The advantage over MedGemma, GPT-OSS, and Muse persisted with relaxed limits and BM25. Against Inkling 2 Mini (91.5% relaxed, 92.4% with BM25) no difference was detected, but the intervals do not exclude Inkling being higher by up to 4 points (registry reference, relaxed; −4.1 to 5.9) or 9 points (clinician reference; −9.1 to 2.4), or CueCut being higher by up to 6 points (registry). The BM25 arm is itself a fixed-size-chunk arm: a strong reader with chunks (92.4%) did not differ detectably from events, so the case for CueCut rests on cost, reliability, and no generation, not accuracy. Because the index is built once per patient, the projected time advantage grows with the number of questions per patient, as in registry construction, where many predefined questions are asked of each patient, possibly again as records grow; at one question it is small or absent for several readers (break-even about 4.5 questions for GPT-OSS, 2 for MedGemma). New question types need new query rules, and batching or prefix caching would shrink the ratios.

GPT-OSS was as accurate when it returned an output (conditional accuracy difference 1.0 point; −2.9 to 4.8), so its gap is largely operational and reflects reader configuration and limits of whole-record reading,[1, 2,14, 35] not general reader failure. CueCut is a research prototype for informatics researchers, not for clinical or autonomous use without prospective validation and oversight.

Where the clinician reference and registry differed (7 longitudinal questions), CueCut sided with the registry 4 times and the clinicians once. Its yield was 1.4 points lower under the clinician reference (and 3.2 points lower on longitudinal questions, 88.3% against 91.5%; Fig. 3A), consistent with its development on registry labels; the readers did not fall.

### 4.1. Limitations

1. **Answerer differs**. The answerer differs between arms (deterministic rules versus language-model readers); this is not a controlled chunk-versus-event test. CueCut was fine-tuned on registry labels and its rules came from development errors, while the readers received one generic prompt, 4-bit weights, and no few-shot examples, so the contrast is tuned system versus generic readers.
2. **Reused cohort**. The 100 patients are a subset of a sample on which CueCut was already scored once; it was developed on the same registry’s development patients, which favours it. No study patient trained or tuned it, but the result is not independent confirmation, reader pretraining exposure is unknown, and no prospective or unseen-hospital claim follows.
3. **Reference standard**. References come from registry and administrative fields, each a single abstraction, and were not adjudicated. The clinician reference covers 30 patients and omits the 11 unadjudicated reader disagreements, probably the hardest questions; the physician readers are co-authors, so the reference is not fully independent.
4. **Precision differs between arms**. The readers ran at 4-bit precision, which may lower their accuracy, possibly unequally across architectures; no full-precision run was made.
5. **Post hoc readers**. Inkling 2 Mini and Muse Glimmer 30B were added after the first results were known, one run each, on a newer llama.cpp build and at temperature 0 although Inkling’s model card recommends 1.0, which may understate its accuracy; the best reader configuration was chosen after all results were seen.
6. **Reader configuration and retrieval**. The post hoc sensitivity run relaxed only the output cap, deadline, and retry, for failure rows only; 68 context failures and 18 unfinished rows remained, and truncation, segmentation, and reasoning settings were untested. Retrieval used one sparse retriever.
7. **Limited external evidence**. The only external test, 20 MIMIC-IV notes, was exploratory and negative.
8. **Descriptive, single-institution comparison**. All notes and references come from one institution’s registry, and the 694 questions are fixed templates, narrower than open-ended questions. The question sets overlap and the sample is small. No hypothesis was prespecified, nothing was adjusted for multiplicity, McNemar tests ignore clustering, and all statements are descriptive.
9. **Roster and cost**. Two planned readers did not complete. Time boundaries differ between CueCut and the readers, and energy is estimated, not measured (Supplements S2, S12).

## 5. Conclusions

In one registry, for predefined clinical information extraction from longitudinal CABG records, structured event-level indexing with CueCut offered a computationally efficient alternative to repeated generative reasoning: its yield (92.2%) exceeded that of MedGemma, GPT-OSS, and Muse Glimmer 30B in every configuration at the question level (GPT-OSS relaxed lower bound 0.1; patient-averaged, –0.2 to 7.6), with no operational failures and 8.5 to 10.6 times less time per correct answer than Inkling 2 Mini, whose yield it did not differ from detectably (relaxed 91.5%, BM25 92.4%). These descriptive, single-registry results need prespecified independent evaluation.

## Supporting information

TRIPOD-LLM checklist

## Ethics approval

Mass General Brigham Institutional Review Board protocol 2025P002507, with a waiver of informed consent (Materials and methods). The MIMIC-IV-Note 2.2 evaluations (Supplement S3–S4) used a de-identified resource accessed through PhysioNet credentialed access under its data use agreement; all processing used locally hosted models and no note text was sent to external services.

## CRediT authorship contribution statement

**Amir Rouhollahi:** Conceptualization, Methodology, Investigation, Software, Formal analysis, Data curation, Visualization, Writing – original draft, Writing – review & editing. **Ali Homaei:** Validation, Data curation (clinician reference labelling), Writing – review & editing. **Edoardo Zancanaro:** Validation, Data curation (clinician reference labelling), Writing – review & editing. **Shahab Masoumi:** Validation, Data curation (clinician reference labelling), Writing – review & editing. **Sary Aranki:** Resources, Data curation, Writing – review & editing. **Borami Shin:** Resources, Data curation, Writing – review & editing. **Farhad R. Nezami:** Conceptualization, Resources, Supervision, Project administration, Writing – review & editing.

## Data availability

Patient-level CABG data, notes, keys, and row-level predictions are restricted institutional material and cannot be shared, and CueCut’s model weights are not shared because they were trained on identifiable institutional notes (IRB and institutional restrictions apply). The code, including the reader scripts and the scorer (PolyForm Noncommercial License 1.0.0), is available from the corresponding author on reasonable request and will be released publicly on acceptance; it contains no patient data or weights. MIMIC-IV-Note 2.2 is available to credentialed users through PhysioNet under its data use agreement, and credentialed users can follow the documented MIMIC subset procedure; no MIMIC text or row-level output is redistributed. All aggregate results are in this article and its supplement.

## Supplementary material

Supplements S1–S16 (models, software and provenance, run-status details, the MIMIC-IV length-of-stay evaluation with Tables S1–S2 and Figure S1, the CABG mention-agreement pilot, the earlier CueCut aggregate on the 300-patient sample, the clustered-statistics details with Tables S3–S5, the reader sensitivity details with Tables S6–S9, the patient-averaged endpoint with Tables S10–S11, the error profile with Table S12, reader resource telemetry with Table S13, the retrieval arm with Tables S14–S17, resource use with confidence intervals with Tables S18–S19, the clinician reference with Tables S20–S27, the tables moved from the main text, S28–S30, the reader prompt and clinician labelling instructions, S15, and the time-amortization projection with Tables S31–S32 and Figure S2, S16) are in the separate supplementary file.

## Declaration of generative AI and AI-assisted technologies in the writing process

During the preparation of this work the authors used Claude (Anthropic) to assist with programming and with editing the manuscript text. The authors conceived and designed the study, directed and checked all analyses, and reviewed and edited all content, and take full responsibility for the content of the published article. The evaluated language models are study subjects and were run locally.

