## Supplementary material for "CueCut: Non-Generative Event-Based Retrieval for Efficient Clinical Information Extraction from Longitudinal Health Records"


Supplement to the International Journal of Medical Informatics Original Research manuscript. Reference numbers [30], [31] refer to the main manuscript's reference list and are reproduced at the end of this file. In tables, CueCut denotes CueCut (the event-index system) of the main text.

Two further local readers, Inkling 2 Mini (“Inkling”) and Muse Glimmer 30B (“Muse”), were added after the results for MedGemma and GPT-OSS were known, so their addition is post hoc. They were run on the same 100 patients and 694 questions under the same protocol in the same three arms (original settings, relaxed settings, and BM25 retrieval; “original”, “relaxed” and “retrieval” in the tables) and rescored against the clinician reference. They appear in S1, S2, S6, S7, S9–S13. They were not run on the MIMIC-IV evaluations of S3 and S4. All system estimates and paired differences carry patient-clustered bootstrap 95% CIs, computed by one method for all five systems and every configuration (main text, Uncertainty); Wilson intervals (questions treated as independent) appear only for single-proportion descriptive rates (operational failures, abstentions, and reader–registry or clinician–registry agreement). Comparisons among the added readers and a few resource statistics that were not computed are marked “not computed”.

#### Supplement S1. Models, software and provenance

The analysis code, scoring rules and run settings were fixed before the corresponding runs (the two added readers were run post hoc, as stated below); SHA-256 digests of the code, settings, model files and result files are kept by the authors and available on request. Patient-level contents are not released.

**Models and runtimes.** CueCut ran from original checkpoints (PyTorch and Transformers, unquantized) on one NVIDIA RTX 6000 Ada GPU (48 GB nominal; 46,068 MiB reported by the driver), the same GPU for all arms. The readers ran as GGUF files in llama.cpp.

| Component | Source and revision | File and size | SHA-256 prefix | Precision and runtime |
| --- | --- | --- | --- | --- |
| CueCut, encoders | Original checkpoints; three XLM-RoBERTa-large encoders (24 layers, hidden size 1,024), one per training seed | 558,840,832 parameters each (safetensors count) | – | FP32 weights, unquantized; inference on the GPU (event extraction under BF16 autocast; study-model encode without autocast); the three study models reuse these encoder weights (head-only training) |
| CueCut, heads | Original checkpoints | Event heads 6,536,641 and study heads 7,605,223 parameters per seed | – | FP32; some cached event vectors held in FP16 and reconstructed as FP32 for the index heads; role probabilities FP32; study-model inference without autocast. The study heads contain the event heads (bit-identical) plus 1,068,582 study-type parameters, the only parameters trained for the study head. Unique parameters: 566,446,055 per seed; 1,699,338,165 for three seeds |
| MedGemma 27B text-IT | Hugging Face `Mungert/medgemma-27b-text-it-GGUF`, revision `6da1e1a1f0f207db1f1bc6c304292934c12f56ae` | `medgemma-27b-text-it-q4_k_m.gguf`; 16,349,514,848 bytes (16.35 GB) | `f5089958` | Q4_K_M; tensor mix by parameter elements: Q4_K 79.57%, Q5_K 7.70%, Q6_K 12.72%, F32 0.01%; all 63 layers on the GPU |
| GPT-OSS 20B (mixture of experts; 21 B total, about 3.6 B active per token, as stated in the OpenAI model card) | Hugging Face `unsloth/gpt-oss-20b-GGUF`, revision `d449b42d93e1c2c7bda5312f5c25c8fb91dfa9b4` | `gpt-oss-20b-Q4_K_M.gguf`; 11,624,759,488 bytes (11.62 GB) | `c2753664` | Q4_K_M file; tensor mix: MXFP4 91.37% (the 72 expert tensors keep the publisher's native 4-bit MXFP4), Q5_0 4.38%, Q8_0 2.85%, Q4_K 1.35%, F32 0.04%; all 25 layers on the GPU |
| Inkling 2 Mini (Thinking Machines Lab; looped mixture-of-experts transformer; Apache 2.0) | Hugging Face `unsloth/Inkling-2-Mini-GGUF`, revision `8078d149286eec7193795413b9e0643da6d11fa1`; base model `thinkingmachines/Inkling-2-Mini`, revision `c9d02830` | `Inkling-2-Mini-UD-Q4_K_M.gguf` (the mainline-compatible file of that revision, renamed to `.gguf`); 16,610,544,608 bytes (16.61 GB) | `78fcedcf` | UD-Q4_K_M file; all 49 layers on the GPU; 31.3 GiB GPU memory after load; startup 16 s; long-prompt test (119,784 tokens): 387 prompt tokens/s, 46.6 generated tokens/s |
| Muse Glimmer 30B (Meta Superintelligence Lab; Apache 2.0) | Hugging Face `meta-models/Muse-Glimmer-30B-GGUF`, revision `70bf1b61ac09f91b24d39038091b41c582bc5d7a`; base model `meta-models/Muse-Glimmer-30B` | `Muse-Glimmer-30B-KQuant-17GB-Q4_K_M.gguf`; 16,756,683,904 bytes (16.76 GB) | `4cc57c0f` | Q4_K_M file; all 53 layers on the GPU; 22.5 GiB GPU memory after load; startup 36 s; long-prompt test (119,768 tokens): 1,556 prompt tokens/s, 37.6 generated tokens/s |
| llama.cpp `llama-server` | Pinned source revision `339f3242` | Pinned build | `85573f1f` (binary) | Settings below; MedGemma and GPT-OSS |
| llama.cpp `llama-server`, second build | Release tag `v1.1.0`, commit `171527522610996f5f0acf12334e185156ca8f44` | Build number 12774 (committed 2026-11-26) | – | CUDA build; used for Inkling and Muse only, because the first build predates both architectures; binary hash recorded in the run freeze |

*Note.* Server settings were identical for MedGemma and GPT-OSS and fixed in advance: context 131,072 tokens, one slot, batch and micro-batch size 256, F16 KV cache offloaded to the GPU, flash attention auto, 8 CPU threads, chat template via `-jinja`, `-reasoning auto` with `-reasoning-format deepseek` (GPT-OSS reasoning effort left at the template default), temperature 0, seed 12062026, JSON-schema-constrained output (fields `reasoning` and `answer`), and an output cap of 1,024 tokens (8,192 in the sensitivity and retrieval arms). Revision hashes are the full Hugging Face commit hashes; SHA-256 values are prefixes.

**Added readers (Inkling, Muse).** Both were added post hoc, after the results for MedGemma and GPT-OSS were known; both models were released after the cohort's notes were written and after CueCut was fixed, and neither saw any project data. The protocol, prompts, answer format, request builder, answer parser, context-admission rule, scorer, retriever, three arms, and the server settings listed above (including temperature 0, seed 12062026, one slot, context 131,072 tokens, `-jinja`, `-reasoning auto`, `-reasoning-format deepseek`, and `-prefill-assistant`; each model's own default chat template and default reasoning effort) were unchanged. Four deviations apply to these two readers only. (i) They ran on a newer llama.cpp build (second build in the table) because the first build predates both architectures; the server flags were the same. (ii) The code that starts and stops the server, checks GPU placement (all layers on the GPU, verified from the server log), and keeps the deadline bookkeeping was reimplemented; the request builder, answer parser, HTTP client, outcome classifier, record loader, scorer, and retriever were reused unchanged. (iii) Temperature 0 was kept for comparability although the Inkling model card recommends 1.0, so Inkling may have been run below its best setting. (iv) An idle unrelated process (5.4 GiB, no GPU utilisation) stayed on the GPU, leaving 40.6 GiB for the readers. Before any clinical call, a test with fictional text confirmed for each reader full GPU placement at 131,072 tokens of context, a schema-valid short answer, a long prompt of about 120,000 tokens, and equal token counts from the server and from the tokenizer endpoint. Training-data cut-off dates, where the model documents state one: GPT-OSS, June 2024 (OpenAI model card); Muse, January 4, 2026 (Hugging Face model card). The MedGemma technical report and the Inkling model card state no cut-off date, so none is reported for those readers.

The scoring results are locked. The planned reader set remains incomplete, because two planned readers did not finish. The figure and table package is aggregate-only.

#### Supplement S2. Run-status details

**Prediction set.** The set has 200 source units and 199 units with rows (one selected patient has no longitudinal question). CueCut, MedGemma, and GPT-OSS each have 694 final rows. For Inkling and Muse all 694 questions were run in the original and retrieval arms, and the relaxed arm re-ran their operational failures. Mistral has 8 valid-answer rows, 1 timeout, and 685 rows with status “not run”; Llama has 694 not-run rows. No expected row was dropped. Statuses used: valid answer, valid abstention, and the failure statuses listed in Methods.

**Timing boundaries.** The run log reports a setup time of 2,834.389 s (start of the run through the first reader, including preflight checks and CueCut), a total run time of 13,932.386 s, and an overall elapsed time of 14,580.993 s. Setup is nested within the run time and may overlap CueCut’s own timing, so these are not additive. The scoring step took 0.466 s; this is overhead, not model time. Software-scoring and failed-attempt overhead are separate from prediction costs.

**Planned but incomplete readers.** Mistral Small 3.2 24B and Llama 3.3 70B were part of the prediction protocol. Mistral produced 8 valid answers, 1 timeout, and 685 not-run rows (400,020 input and 528 output tokens over its 8 measured rows); all 694 Llama rows were not run. Their 1,388 rows were excluded from scoring because the runs are incomplete; no accuracy is reported. Cached input tokens for the scored readers were 18,128,598 (MedGemma) and 17,187,445 (GPT-OSS); question-wall sums were 7,343.889 s and 3,368.343 s, and CueCut’s per-view sum was 2,173.992 s over 200 views (once-per-run close 4.576 s). The 3,470-row inventory comprises five systems at 694 rows each.

**Reader failure subtypes.** MedGemma: 27 context failures, 11 cap/finish. GPT-OSS: 7 context failures, 105 cap/finish. Telemetry is therefore missing for 34 context-failure rows.

**Added readers: failure subtypes.** Original settings: Inkling 165 operational failures (27 context, 135 output cap or unfinished, 3 transport timeouts) and Muse 92 (7 context, 85 output cap or unfinished). Relaxed re-run: all 165 Inkling and all 92 Muse failure rows were re-run; 35 Inkling rows (27 context, 8 output cap or unfinished) and 7 Muse rows (context) remain failures. Retrieval: Inkling 11 failures (output cap or unfinished), Muse 0. No scorer-invalid output occurred in any of the six arms. Usage data are missing for 30 Inkling rows in the original arm and 27 in the relaxed arm, and for 7 Muse rows in both (694 of 694 in the retrieval arm for both).

**Quantized-port history of CueCut (not the readers' quantization; not evaluated here).** A separate port converted three encoders to a mixed Q4_K/Q6_K/F32 tensor composition; six original head groups loaded exactly. Probes on fictional text passed their float checks, while the quantized head fixture recorded 212 descriptive argmax differences. A two-note full-pipeline fixture matched its gated float outputs but returned all-null answers and no stays; the quantized route changed eight answers and 39 output paths. These fixtures measure no clinical performance and do not affect the original-checkpoint results.

### Supplement S3. Exploratory MIMIC-IV length-of-stay evaluation: details

A separate post-hoc evaluation used 20 MIMIC-IV [30] discharge summaries and one question per note, answered by the same three systems. The question asked for the number of calendar days between admission and discharge for the stay in which CABG was performed, as a whole number or null if the note does not establish it. Answers were scored by exact integer match against administrative admission and discharge dates, using the unchanged scorer. This evaluation has its own denominator and is never pooled with the main cohort. Cohort selection had already required ordered admission and discharge dates, so the references are administrative, not independent clinical adjudication. It used MIMIC-IV-Note 2.2 [31] under PhysioNet credentialed access, with locally hosted models and no note text sent to external services.

All 60 outputs (20 per system) were terminal and scored; none were invalid, operational failures, or not run. CueCut and GPT-OSS abstained on all 20 notes; for them accuracy among answers is undefined. MedGemma gave 6 answers (3 correct, 3 wrong) and 14 abstentions; yield was 3/20 (15%). No abstention is counted as correct.

Table S1: Length-of-stay evaluation (20 notes per system).

| System | Answer-bearing outputs | Correct | Wrong | Abstain | Invalid | Operational or not run | Exact match / 20 (yield) |
| --- | ---: | ---: | ---: | ---: | ---: | ---: | ---: |
| CueCut (original checkpoints) | 0 | 0 | 0 | 20 | 0 | 0 | 0/20 (0%) |
| MedGemma | 6 | 3 | 3 | 14 | 0 | 0 | 3/20 (15%) |
| GPT-OSS | 0 | 0 | 0 | 20 | 0 | 0 | 0/20 (0%) |

The evaluation used 20 retained MIMIC-IV discharge summaries with one length-of-stay question each. The completed re-run reused the 20 abstentions of CueCut from an earlier failed attempt without rerunning it, and completed all 40 reader rows that had never been attempted. All 60 final rows were then submitted to the unchanged exact-integer scorer. The pooled totals (3 correct, 3 wrong, 54 abstentions) are bookkeeping only and not an arm-level estimate. The earlier failed attempt is disclosed here. The result cannot replace or revise the main comparison.

Per-view wall sums, once-per-run close and load times, arm elapsed times, and per-step clocks are different boundaries and must not be added. CueCut's encoder positions and reader tokens are not comparable. The re-run elapsed time was 140.608246 s (140.762772 s overall); these clocks include setup and validation. Overall elapsed time across the four sequential prediction attempts was 96.680454486 s (first attempt, failed), 0.114264070 s (re-run attempt 1, failed), 0.164631171 s (re-run attempt 2, failed), and 140.762772029 s (re-run attempt 3, complete), totaling 237.722121756 s. This sum excludes idle gaps, earlier feasibility work, and the scoring step; it is not an arm-level cost or a single-run wall time. The first attempt included the carried CueCut execution, so it is not pure overhead. Its run

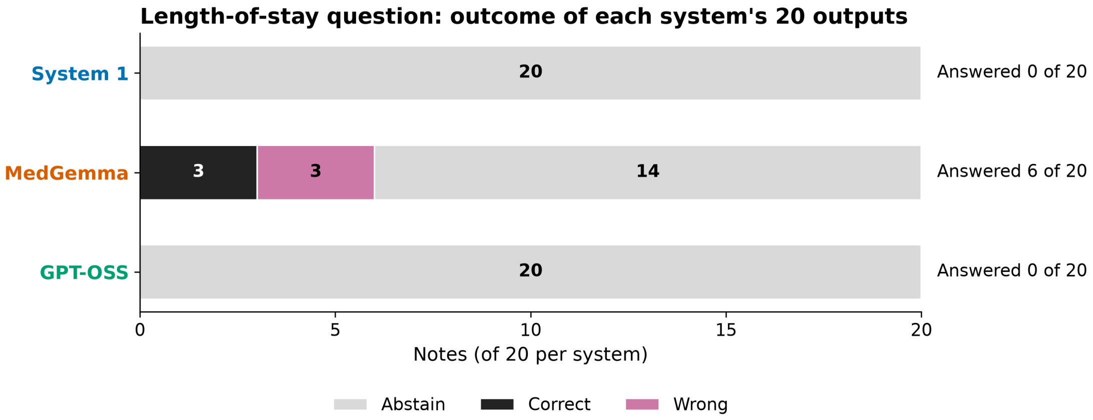


Figure S1: Length-of-stay score outcomes (correct, wrong, abstain) for each system, 20 notes per system. CueCut and GPT-OSS abstain on all 20; MedGemma answers 6 (3 correct, 3 wrong) and abstains on 14.

Table S2: Resource use, length-of-stay evaluation (20 notes per system).

| System | Input tokens / encoder positions | Output tokens | Total | Cached input | Per-note view wall (20 notes) | Arm elapsed | Other measured costs |
|---|---|---|---|---|---|---|---|
| CueCut (original checkpoints) | 674,652 XLM-R positions | 0 generated tokens | 674,652 positions | Unmeasured | 2.259038 s | 53.829254 s supervised run wall | Attended 674,652; padded 688,056; close 3.627590 s once; model load 3.231449 s and tokenizer load 1.778092 s once |
| MedGemma | 67,790 reader API tokens | 1,177 | 68,967 tokens | 19 | 4.219171 s | 90.476614 s (startup 4.736802 s) | Encoder positions and model/tokenizer load unmeasured |
| GPT-OSS | 64,913 reader API tokens | 1,875 | 66,788 tokens | 3,648 | 1.046306 s | 26.183075 s (startup 3.935974 s) | Encoder positions and model/tokenizer load unmeasured |

time (95.523999 s), actual setup (95.318577 s), and elapsed time (95.527294 s) are nested, different boundaries and are not added to the overall sum.

#### Supplement S4. CABG mention-agreement pilot (20 notes, separate denominator)

This exploratory pilot compared agreement among the three systems on a status-insensitive textual mention of a CABG procedure in 20 retained MIMIC-IV discharge summaries (10 CABG-coded and 10 uncoded admissions, one per subject; the billing code was used only for sampling and hidden from the models). It measures agreement among AI systems only, not accuracy: outputs are provisional labels, no independent reference exists, and a mention does not establish that surgery occurred in the indexed admission.

Valid yes/no answers: CueCut 13 yes and 7 no; MedGemma 7 yes, 9 no, and 4 invalid; GPT-OSS 2 yes, 8 no, and 10 invalid. Invalid responses are unavailable, not negative. Agreement over all 20 notes was CueCut–MedGemma 14/20 (2 disagreements, 4 unavailable), CueCut–GPT-OSS 8/20 (2 disagreements, 10 unavailable), and MedGemma-GPT-OSS 10/20 (0 disagreements, 10 unavailable). Among jointly valid answers, agreement was 14/16, 8/10, and 10/10. On the 10 notes where both language models gave the same label, CueCut agreed on 8. These counts are not pooled with, and cannot revise, the other denominators. Four-field review forms for the same 20 reports were returned, but their authorship is unverified and they were not scored.

### Supplement S5. Earlier CueCut aggregate on the 300-patient archived sample

Training detail: CueCut's study-type head used 7,129 items, and 41 further labelled bundles were used for evaluation. CueCut's final configuration was scored once on 2026-10-13 on the 300-patient archived evaluation sample from which the 100 study patients were drawn. The published aggregate of that scoring (earlier benchmark protocol) gives 1,131/1,200 correct (94.25%) on the record questions (300 patients) and 779/909 (85.70%) on the longitudinal questions (298 scored patients). The present study's results for CueCut on its 100-patient subset are 380/400 (95.0%) and 260/294 (88.4%). Caveats: (i) the denominators include the 100 study patients, so this is not an independent result; (ii) no aggregate for the 200 patients outside the study cohort exists, and none was computed because that needs row-level data; (iii) the earlier question sets are larger (same question templates), and scorer identity with the present study was not re-verified; (iv) the two readers of this study were not run on the 300-patient sample. Two further caveats on provenance: the pretraining data of MedGemma, GPT-OSS, and CueCut's base encoder are outside the overlap check, and a verbatim-text search covered only the earlier checkpoints, so for the labelled bundles disjointness rests on code assertions.

### Supplement S6. Patient-clustered statistics: details

Per-question outcomes for the three systems (694 questions each) were re-derived in the private environment by re-applying the unchanged, pre-specified scoring rules to the archived predictions. Per-system and per-question-set scorer, status, and operational counts equalled the archived aggregate exactly; any mismatch would have halted the analysis before statistics were computed, and none occurred. Patients (100) were resampled with replacement with all of a patient's questions together, 10,000 replicates, percentile 95% CIs, the same resampled patients for all systems. A replicate with a zero denominator would contribute no value; none occurred. Outputs are descriptive; no multiplicity adjustment was made.

Paired differences in the original arm (CueCut minus reader, percentage points, patient-clustered 95% CI), all questions: Inkling yield 16.7 (12.0 to 21.5) and conditional accuracy $-6.8$ ($-10.0$ to $-3.8$); Muse yield 10.8 (7.3 to 14.3) and conditional accuracy $-1.6$ ($-4.8$ to 1.4); the record and longitudinal differences are in Table S29. Comparisons among readers and the matched-subset analysis were not computed for the added readers.

### Supplement S7. Reader sensitivity analysis: details

The sensitivity run re-ran only the 150 operational-failure rows (MedGemma 38, GPT-OSS 112) with the output cap raised from 1,024 to 8,192 tokens, the per-question deadline from 300 to 900 seconds, and one retry after a transport error or timeout; model files, server settings, prompts, answer format, decoding (temperature 0, fixed seed), source projection, and scorer were unchanged, and no row that had been answered, abstained, or scored wrong was re-run. Context-overflow rows were tokenized and re-checked against the same admission rule without generation. The protocol was declared before any model call. Re-scoring the original rows with the unchanged scorer reproduced 555 (MedGemma) and 531 (GPT-OSS) correct, and the merged counts used here reproduced the aggregate of the re-run exactly (MedGemma 556 and GPT-OSS 610 correct) before any interval was computed. The first MedGemma attempt was stopped when a free-GPU-memory safety rule, inherited from the primary run, ended the

Table S3: Patient-clustered bootstrap 95% CI for yield and conditional accuracy. For CueCut the two measures coincide.

| System | Question set | Measure | Clustered CI |
| --- | --- | ---: | ---: |
| CueCut | All | Yield, 640/694 | 89.1–95.1 |
| | Record | Yield, 380/400 | 92.0–97.5 |
| | Longitudinal | Yield, 260/294 | 83.4–93.2 |
| MedGemma | All | Yield, 555/694 | 75.5–84.3 |
| | All | Cond. acc., 555/656 | 81.5–87.7 |
| | Record | Yield, 367/400 | 87.5–95.5 |
| | Record | Cond. acc., 367/385 | 93.0–97.4 |
| | Longitudinal | Yield, 188/294 | 57.0–71.2 |
| | Longitudinal | Cond. acc., 188/271 | 63.1–75.8 |
| GPT-OSS | All | Yield, 531/694 | 72.4–80.6 |
| | All | Cond. acc., 531/582 | 88.2–94.1 |
| | Record | Yield, 357/400 | 85.2–93.0 |
| | Record | Cond. acc., 357/383 | 90.1–96.0 |
| | Longitudinal | Yield, 174/294 | 52.8–65.9 |
| | Longitudinal | Cond. acc., 174/199 | 82.0–92.6 |
| Inkling, original | All | Yield, 524/694 | 71.4–79.4 |
| | All | Cond. acc., 524/529 | 98.0–99.8 |
| | Record | Yield, 374/400 | 89.2–97.0 |
| | Record | Cond. acc., 374/377 | 97.9–100.0 |
| | Longitudinal | Yield, 150/294 | 45.1–56.9 |
| | Longitudinal | Cond. acc., 150/152 | 96.7–100.0 |
| Muse, original | All | Yield, 565/694 | 78.7–83.9 |
| | All | Cond. acc., 565/602 | 91.9–95.7 |
| | Record | Yield, 387/400 | 93.8–99.0 |
| | Record | Cond. acc., 387/391 | 97.6–100.0 |
| | Longitudinal | Yield, 178/294 | 55.4–65.3 |
| | Longitudinal | Cond. acc., 178/211 | 79.2–89.2 |

Table S4: Descriptive exact McNemar tests on yield correctness over the matched 694 question rows. $b$ = questions only the first system answered correctly; $c$ = only the second. The test ignores patient clustering, so p-values are anti-conservative.

| Comparison | Question set | $b$ | $c$ | Exact two-sided p |
| --- | --- | ---: | ---: | ---: |
| CueCut vs MedGemma | All | 113 | 28 | $2.6 \times 10^{-13}$ |
| | Record | 29 | 16 | 0.073 |
| | Longitudinal | 84 | 12 | $1.8 \times 10^{-14}$ |
| CueCut vs GPT-OSS | All | 134 | 25 | $3.2 \times 10^{-19}$ |
| | Record | 38 | 15 | 0.0022 |
| | Longitudinal | 96 | 10 | $8.7 \times 10^{-19}$ |
| MedGemma vs GPT-OSS | All | 88 | 64 | 0.062 |
| | Record | 29 | 19 | 0.19 |
| | Longitudinal | 59 | 45 | 0.20 |
| CueCut vs Inkling, original | All | 141 | 25 | $7.9 \times 10^{-21}$ |
| | Record | 23 | 17 | 0.43 |
| | Longitudinal | 118 | 8 | $3.2 \times 10^{-26}$ |
| CueCut vs Muse, original | All | 104 | 29 | $4.1 \times 10^{-11}$ |
| | Record | 10 | 17 | 0.25 |
| | Longitudinal | 94 | 12 | $6.2 \times 10^{-17}$ |

server during a long request while another service held GPU memory; its last timed-out row and the rows after it were discarded, the 6 completed rows were kept, the competing service was paused, and the run resumed with identical settings. No timeouts, parse failures, or transport errors occurred in

Table S5: Matched-subset analysis: conditional accuracy (%) on the questions that all three systems scored (562 overall, 374 record, 188 longitudinal), with patient-clustered 95% CIs, and pairwise differences in percentage points.

| Question set | $n$ | CueCut | MedGemma | GPT-OSS |
|---|---|---|---|---|
| All | 562 | 93.4 (90.5–96.1) | 88.3 (85.3–91.1) | 92.0 (89.2–94.6) |
| Record | 374 | 94.7 (91.4–97.4) | 95.2 (92.8–97.3) | 93.6 (90.5–96.3) |
| Longitudinal | 188 | 91.0 (85.8–95.5) | 74.5 (67.5–81.2) | 88.8 (83.3–93.9) |
| Differences (pp) | | | | |
| Question set | | CueCut − MedGemma | CueCut − GPT-OSS | MedGemma − GPT-OSS |
| All | | 5.2 (1.4 to 8.9) | 1.4 (−2.0 to 4.7) | −3.7 (−7.5 to 0.2) |
| Record | | −0.5 (−4.2 to 2.9) | 1.1 (−2.9 to 4.9) | 1.6 (−1.6 to 5.0) |
| Longitudinal | | 16.5 (9.0 to 23.9) | 2.1 (−3.4 to 7.5) | −14.4 (−21.9 to −6.5) |

the completed re-run, so the retry was never used. Cost of the re-run: MedGemma, 11 generation requests (565,739 input and 58,041 output tokens); GPT-OSS, 105 generation requests (5,391,148 input and 152,631 output tokens); the 34 context rows were rejected without generation.

**Added readers.** The same re-run rule (output cap 8,192 tokens, deadline 900 seconds, one retry only after a transport error or timeout) was applied to all 165 Inkling and all 92 Muse operational-failure rows of the original arm; the context-admission check was repeated on the context rows without generation. Sensitivity yield is the originally correct rows plus the recovered correct rows, over 694. Inkling: 111 correct, 18 wrong, 1 abstention recovered; 35 rows still failed. Muse: 33 correct, 16 wrong, 36 abstentions recovered; 7 rows still failed. Re-run cost: Inkling 6,535,350 input and 321,916 output tokens; Muse 3,279,358 input and 128,705 output tokens (all rows run in that arm). The differences below are CueCut minus reader. The matched-subset analysis and the comparisons among readers were not computed for the added readers.

Table S6: Outcome of re-run rows by original failure category.

| Reader | Original failure | Rows | Recovered: correct / wrong / abstain | Still failed |
|---|---|---|---|---|
| MedGemma | Output cap / unfinished | 11 | 1 / 1 / 2 | 7 (unfinished at 8,192 tokens) |
| MedGemma | Context overflow | 27 | 0 | 27 (inputs 129,000–197,000 tokens) |
| GPT-OSS | Output cap / unfinished | 105 | 79 / 20 / 3 | 3 (unfinished at 8,192 tokens) |
| GPT-OSS | Context overflow | 7 | 0 | 7 |
| Inkling | Output cap / unfinished (135) or transport timeout (3) | 138 | 111 / 18 / 1 | 8 (unfinished at 8,192 tokens) |
| Inkling | Context overflow | 27 | 0 | 27 |
| Muse | Output cap / unfinished | 85 | 33 / 16 / 36 | 0 |
| Muse | Context overflow | 7 | 0 | 7 |

Table S7: Sensitivity yield and conditional accuracy with patient-clustered bootstrap 95% CI. CueCut is unchanged from the primary analysis.

| System | Question set | Measure | Clustered CI |
| --- | --- | ---: | ---: |
| CueCut | All | Yield, 640/694 | 89.1–95.1 |
| | Record | Yield, 380/400 | 92.0–97.5 |
| | Longitudinal | Yield, 260/294 | 83.4–93.2 |
| MedGemma | All | Yield, 556/694 | 75.6–84.5 |
| | All | Cond. acc., 556/660 | 81.0–87.4 |
| | Record | Yield, 368/400 | 87.8–95.5 |
| | Record | Cond. acc., 368/386 | 93.0–97.4 |
| | Longitudinal | Yield, 188/294 | 57.0–71.2 |
| | Longitudinal | Cond. acc., 188/274 | 62.2–75.2 |
| GPT-OSS | All | Yield, 610/694 | 84.2–91.3 |
| | All | Cond. acc., 610/684 | 86.0–92.2 |
| | Record | Yield, 366/400 | 87.8–94.8 |
| | Record | Cond. acc., 366/395 | 89.5–95.5 |
| | Longitudinal | Yield, 244/294 | 77.7–88.2 |
| | Longitudinal | Cond. acc., 244/289 | 79.6–89.2 |
| Inkling, relaxed | All | Yield, 635/694 | 87.1–95.3 |
| | All | Cond. acc., 635/659 | 94.6–98.0 |
| | Record | Yield, 383/400 | 91.8–99.0 |
| | Record | Cond. acc., 383/388 | 97.1–100.0 |
| | Longitudinal | Yield, 252/294 | 78.6–91.8 |
| | Longitudinal | Cond. acc., 252/271 | 89.2–96.3 |
| Muse, relaxed | All | Yield, 598/694 | 83.2–88.8 |
| | All | Cond. acc., 598/687 | 84.7–89.3 |
| | Record | Yield, 389/400 | 94.2–99.5 |
| | Record | Cond. acc., 389/396 | 96.2–99.7 |
| | Longitudinal | Yield, 209/294 | 65.3–76.4 |
| | Longitudinal | Cond. acc., 209/291 | 66.3–77.0 |

Table S8: Sensitivity analysis: paired differences in percentage points (patient-clustered bootstrap 95% CI) and descriptive exact McNemar tests on yield correctness ($b$ = only the first system correct; $c$ = only the second; the test ignores patient clustering, so p-values are anti-conservative).

| Comparison | Question set | Yield | Cond. accuracy | $b/c$ | p |
| --- | --- | ---: | ---: | ---: | ---: |
| CueCut − GPT-OSS | All | 4.3 (0.1 to 8.5) | 3.0 (−0.8 to 6.9) | 63/33 | 0.003 |
| | Record | 3.5 (−1.0 to 8.0) | 2.3 (−1.7 to 6.2) | 29/15 | 0.049 |
| | Longitudinal | 5.4 (−0.7 to 11.2) | 4.0 (−2.0 to 9.8) | 34/18 | 0.036 |
| CueCut − MedGemma | All | 12.1 (7.3 to 17.1) | 8.0 (4.4 to 11.5) | 112/28 | $4.2 \times 10^{-13}$ |
| | Record | 3.0 (−1.7 to 8.0) | −0.3 (−3.8 to 2.9) | 28/16 | 0.096 |
| | Longitudinal | 24.5 (16.8 to 32.1) | 19.8 (13.1 to 26.3) | 84/12 | $1.8 \times 10^{-14}$ |
| CueCut − Inkling | All | 0.7 (−4.1 to 5.9) | −4.1 (−7.3 to −1.1) | 45/40 | 0.67 |
| | Record | −0.8 (−5.2 to 4.0) | −3.7 (−7.0 to −0.7) | 15/18 | 0.73 |
| | Longitudinal | 2.7 (−4.9 to 10.9) | −4.6 (−9.8 to 0.4) | 30/22 | 0.33 |
| CueCut − Muse | All | 6.1 (2.3 to 9.8) | 5.2 (1.7 to 8.6) | 75/33 | $6.6 \times 10^{-5}$ |
| | Record | −2.3 (−5.8 to 1.5) | −3.2 (−6.5 to −0.2) | 8/17 | 0.11 |
| | Longitudinal | 17.3 (11.1 to 23.9) | 16.6 (10.5 to 23.2) | 67/16 | $1.4 \times 10^{-8}$ |
| MedGemma − GPT-OSS | All | −7.8 (−11.9 to −3.7) | −4.9 (−8.9 to −0.9) | 39/93 | $2.9 \times 10^{-6}$ |
| | Record | 0.5 (−3.7 to 4.7) | 2.7 (−0.6 to 6.2) | 22/20 | 0.88 |
| | Longitudinal | −19.0 (−25.9 to −12.2) | −15.8 (−22.9 to −8.8) | 17/73 | $1.9 \times 10^{-9}$ |

#### Supplement S8. Patient-averaged secondary endpoint

The analysis plan proposed a patient-averaged yield but did not fix it as the primary endpoint; it was computed afterwards (post hoc, descriptive). For each patient, correctness (1 if correct; 0 for wrong,

Table S9: Sensitivity analysis, matched subset: conditional accuracy (%) on the questions that all three systems scored (657 overall, 385 record, 272 longitudinal), with patient-clustered 95% CIs, and pairwise differences in percentage points.

| Question set | $n$ | CueCut | MedGemma | GPT-OSS |
| --- | --- | --- | --- | --- |
| All | 657 | 92.4 (89.2–95.3) | 90.0 (87.0–92.8) | 84.5 (81.4–87.6) |
| Record | 385 | 94.8 (91.6–97.5) | 93.0 (89.8–95.8) | 95.3 (93.0–97.4) |
| Longitudinal | 272 | 89.0 (84.0–93.7) | 85.7 (81.0–90.2) | 69.1 (62.9–75.5) |
| Differences (pp) | | | | |
| Question set | | CueCut − MedGemma | CueCut − GPT-OSS | MedGemma − GPT-OSS |
| All | | 7.9 (4.3 to 11.5) | 2.4 (−1.2 to 5.9) | −5.5 (−9.2 to −1.7) |
| Record | | −0.5 (−4.1 to 2.8) | 1.8 (−2.3 to 5.7) | 2.3 (−1.0 to 5.8) |
| Longitudinal | | 19.9 (13.2 to 26.3) | 3.3 (−1.9 to 8.2) | −16.5 (−23.3 to −9.9) |

abstained, invalid, or operational failure) was averaged over all of that patient's questions from both question sets; the patient means were then averaged with equal weight (100 patients; 99 for longitudinal questions). Intervals are patient-clustered bootstrap 95% CIs (10,000 replicates, shared draws across systems, percentile intervals); differences are in percentage points. Multiple comparisons were not adjusted. “Relaxed” rows use the relaxed-setting re-run of reader operational failures only (CueCut unchanged); “Retrieval” rows are the BM25 arm. The endpoint is computed for all five systems with the unified method described in the main text. The overall patient-averaged advantage over GPT-OSS with relaxed limits was 3.7 points (−0.2 to 7.6), so its interval includes zero, whereas the question-level yield advantage was 4.3 points (0.1 to 8.5), whose interval does not; both are reported and neither is preferred. The reader-versus-reader patient-averaged differences are not shown.

Table S10: Patient-averaged yield (%) with patient-clustered 95% CIs for the five systems, by configuration and scope (number of patients). Inkling = Inkling 2 Mini; Muse = Muse Glimmer 30B.

| Configuration | Scope (patients) | CueCut | MedGemma | GPT-OSS | Inkling | Muse |
| --- | --- | --- | --- | --- | --- | --- |
| Original | Overall (100) | 92.9 (89.8–95.6) | 81.6 (77.3–85.7) | 78.5 (74.6–82.3) | 76.2 (72.4–79.8) | 81.1 (78.4–83.6) |
| | Record (100) | 95.0 (92.0–97.5) | 91.8 (87.5–95.5) | 89.2 (85.2–93.0) | 93.5 (89.2–97.0) | 96.8 (93.8–99.0) |
| | Longitudinal (99) | 90.0 (85.2–94.3) | 68.2 (61.1–74.9) | 64.4 (57.6–71.2) | 45.9 (39.4–52.3) | 49.0 (42.7–55.5) |
| Relaxed | Overall (100) | 92.9 (89.8–95.6) | 81.8 (77.4–85.9) | 89.1 (85.7–92.2) | 91.7 (87.6–95.2) | 85.7 (82.8–88.3) |
| | Record (100) | 95.0 (92.0–97.5) | 92.0 (87.8–95.5) | 91.5 (87.8–94.8) | 95.8 (91.8–99.0) | 97.2 (94.2–99.5) |
| | Longitudinal (99) | 90.0 (85.2–94.3) | 68.2 (61.1–74.9) | 86.2 (81.0–90.9) | 84.6 (78.1–90.5) | 59.9 (52.6–67.1) |
| Retrieval | Overall (100) | 92.9 (89.8–95.6) | 80.6 (77.1–84.2) | 88.0 (85.4–90.6) | 93.1 (90.9–95.2) | 83.3 (81.1–85.6) |
| | Record (100) | 95.0 (92.0–97.5) | 94.5 (92.0–96.8) | 96.0 (93.5–98.0) | 98.0 (96.2–99.5) | 97.5 (95.5–99.2) |
| | Longitudinal (99) | 90.0 (85.2–94.3) | 62.4 (54.9–69.9) | 77.8 (72.1–83.3) | 85.0 (79.3–90.2) | 53.2 (46.2–60.2) |

#### Supplement S9. Error profile of the original rows

Counts by question group over the 694 original rows per system (concept: echocardiography and catheterization questions; record: the four record questions; stay/arithmetic: last-admission, prior-admission, and readmission questions). Invalid outputs are scorer-invalid; unscored rows are operational failures.

Inkling and Muse are listed with their overall counts only; the breakdown by question group and by field was not computed for them. By field, CueCut's wrong answers were 10 for length of stay, 10 for prior admissions in 365 days, 6 for discharge date, 4 each for admission date, echocardiography

Table S11: Patient-averaged yield: CueCut minus reader, percentage points (patient-clustered bootstrap 95% CI). Inkling = Inkling 2 Mini; Muse = Muse Glimmer 30B.

| Configuration | Scope | CueCut − MedGemma | CueCut − GPT-OSS | CueCut − Inkling | CueCut − Muse |
|---|---|---:|---:|---:|---:|
| Original | Overall (100) | 11.2 (6.7 to 15.9) | 14.3 (10.0 to 18.6) | 16.7 (12.2 to 21.2) | 11.8 (8.2 to 15.3) |
| | Record (100) | 3.2 (−1.5 to 8.3) | 5.8 (1.0 to 10.5) | 1.5 (−3.2 to 6.2) | −1.8 (−5.5 to 2.0) |
| | Longitudinal (99) | 21.8 (15.2 to 28.5) | 25.5 (19.5 to 31.7) | 44.1 (36.9 to 51.3) | 40.9 (33.6 to 48.2) |
| Relaxed | Overall (100) | 11.1 (6.6 to 15.7) | 3.7 (−0.2 to 7.6) | 1.2 (−3.4 to 6.0) | 7.2 (3.5 to 10.8) |
| | Record (100) | 3.0 (−1.7 to 8.0) | 3.5 (−1.0 to 8.0) | −0.8 (−5.2 to 4.0) | −2.3 (−5.8 to 1.5) |
| | Longitudinal (99) | 21.8 (15.2 to 28.5) | 3.8 (−1.6 to 9.2) | 5.3 (−1.3 to 12.4) | 30.1 (21.9 to 38.3) |
| Retrieval | Overall (100) | 12.2 (8.1 to 16.1) | 4.9 (1.6 to 7.9) | −0.2 (−3.3 to 2.7) | 9.5 (6.1 to 12.7) |
| | Record (100) | 0.5 (−3.2 to 4.0) | −1.0 (−4.5 to 2.2) | −3.0 (−6.2 to −0.3) | −2.5 (−5.5 to 0.2) |
| | Longitudinal (99) | 27.5 (20.5 to 34.7) | 12.2 (7.2 to 17.4) | 4.9 (−0.5 to 10.6) | 36.7 (28.7 to 44.9) |

Table S12: Outcome counts by question group, original rows.

| System | Group | $n$ | Correct | Wrong | Abstain | Invalid | Unscored |
|---|---|---:|---:|---:|---:|---:|---:|
| CueCut | Concept | 161 | 151 | 7 | 3 | 0 | 0 |
| | Record | 400 | 380 | 20 | 0 | 0 | 0 |
| | Stay/arithmetic | 133 | 109 | 18 | 6 | 0 | 0 |
| | All | 694 | 640 | 45 | 9 | 0 | 0 |
| MedGemma | Concept | 161 | 117 | 14 | 14 | 9 | 7 |
| | Record | 400 | 367 | 17 | 1 | 0 | 15 |
| | Stay/arithmetic | 133 | 71 | 36 | 10 | 0 | 16 |
| | All | 694 | 555 | 67 | 25 | 9 | 38 |
| GPT-OSS | Concept | 161 | 115 | 6 | 3 | 0 | 37 |
| | Record | 400 | 357 | 25 | 1 | 0 | 17 |
| | Stay/arithmetic | 133 | 59 | 16 | 0 | 0 | 58 |
| | All | 694 | 531 | 47 | 4 | 0 | 112 |
| Inkling | Concept, record, stay/arithmetic | not computed | | | | | |
| | All | 694 | 524 | 4 | 1 | 0 | 165 |
| Muse | Concept, record, stay/arithmetic | not computed | | | | | |
| | All | 694 | 565 | 13 | 24 | 0 | 92 |

before CABG, and last admission date, 3 for last-admission gap, and 4 across the remaining fields; its 9 abstentions were spread over last-admission gap (3), readmission within 90 days (2), and four fields with one each. MedGemma's wrong answers were mainly prior admissions in 365 days (24), length of stay (14), and cath-echo order (10, with 9 further invalid outputs). GPT-OSS's wrong answers were mainly discharge date (10), length of stay (7), CABG date (6), and last admission date or gap (11); 45 of its 112 operational failures were prior-admissions questions.

#### Supplement S10. Reader resource telemetry (descriptive)

Measured reader token use and time for the 100-patient run are listed for completeness. No accuracy–cost conclusion is drawn. Token totals sum only rows with telemetry (667 of 694 MedGemma rows and 687 of 694 GPT-OSS rows; the missing rows are context failures that made no request), counts use each model's own tokenizer and are not comparable across readers, and no decomposition of setup, loading, inference, indexing, and cleanup was available. CueCut generates no tokens; its encoder processed 48,595,233 attended positions (50,060,325 padded), which are not comparable with reader tokens. Elapsed time includes startup and teardown; CueCut figure is one run wall time for its 200 views.

Table S13: Measured language-model token use and time (100 patients). For Inkling and Muse (original settings, llama.cpp second build), the time is the wall time of the arm as defined in S12 (model load and server start excluded).

| System | Input tokens | Output tokens | Total tokens | Rows with usage data | Elapsed incl. startup (s) |
|---|---:|---:|---:|---:|---:|
| MedGemma | 25,104,640 | 72,374 | 25,177,014 | 667/694 | 7,500.1 |
| GPT-OSS | 23,701,028 | 258,155 | 23,959,183 | 687/694 | 3,473.9 |
| Inkling, original | 24,769,912 | 344,810 | not computed | 664/694 | 16,465.5 |
| Muse, original | 23,722,049 | 341,669 | not computed | 687/694 | 12,366.2 |
| CueCut | 0 generated | 0 | not applicable | not applicable | 2,183.5 |

#### Supplement S11. Retrieval-augmented reader arm

**Design.** The arm was pre-specified in a written protocol, with code and scorer fixed before any model call. Patients (100), questions (694; 400 record, 294 longitudinal), question wording, system prompt, user-message layout, answer format, model files, server profiles (context 131,072 tokens, temperature 0, fixed seed), context-admission check, scorer, and relaxed settings (output cap 8,192 tokens, whole-question deadline 900 seconds, one retry only after a transport error or timeout) are those of the reader sensitivity analysis. Only the text after “Clinical text:” differs.

**Retrieval.** Input is the rendered record as the whole-record readers received it. Each note body is split into windows of 256 whitespace-delimited words with stride 224 (32-word overlap); windows never cross notes. Windows are ranked by Okapi BM25 (k1 = 1.5, b = 0.75, Lucene-style idf) computed over the patient’s own windows; the query is the question text as given to the readers; tokens are lowercased word characters, with no stop-word list, stemming, or synonyms; ties go to the earlier window. The top 32 windows are put back in record order, touching or overlapping windows of one note are merged, non-adjacent passages are separated by a marker line, and each note with a selected passage keeps its header line. The maximum is 8,192 body words, about 12,000 to 13,000 reader tokens by the a-priori estimate of 1.5 to 1.6 tokens per word, comparable to a typical 16k-token retrieval budget. Records of at most about 8,192 words (about one fifth of patients) are given essentially whole, so retrieval changes nothing for them. The window size (about one paragraph), overlap (12.5%), and count were set once a priori and not tuned on any outcome; before fixing the settings, retrieved word counts (median 7,056 to 7,233 words, maximum 8,093) and note-header recovery were checked on all questions with no model call, answer, or score viewed. No dense retriever was used because no suitable embedding model was available offline and approved for the project.

**Budget exceeded.** The tokenizers needed more tokens per word than assumed. Median input at admission was 16.3k tokens for MedGemma (maximum 20.3k) and 14.2k for GPT-OSS (maximum 17.1k); the nominal 16k budget was exceeded on 333 MedGemma and 10 GPT-OSS questions. This was not re-tuned.

**Deviation.** Twice during the MedGemma arm (inputs of about 16k tokens) a request received no response within 900 seconds while the GPU was shared with another project’s process; under the pre-specified rule the arm stopped. Each stalled row was discarded and re-run on a freshly started server with identical settings, and each then answered (a second timeout of the same question would have been kept as a failure; none occurred). The aborted journals are preserved privately. The retry rule was therefore applied as a server restart for these two rows. A separate local service was stopped during the run to free GPU memory and restarted and verified afterwards.

**Added readers.** Inkling and Muse were run in this arm with the same retrieval code, output cap 8,192 tokens, deadline 900 seconds, and retry rule, in the order original arm, relaxed arm, retrieval arm, one server at a time; the retrieval code is independent of the reader, so the retrieved words are the same as for the other readers. Their admission token counts (median, maximum, and the number of questions above the nominal 16k budget) were not computed.

**Analysis.** Scoring, bootstrap (100 patients, 10,000 replicates, same resamples for every system, percentile 95% CIs), and descriptive McNemar tests follow the main analysis. Operational failures stay unscored. One run; no whole-arm retries and no parameter change after seeing results.

Table S14: Retrieval arm: yield and conditional accuracy with patient-clustered bootstrap 95% CI; whole-record readers are the sensitivity results.

| System | Question set | Measure | Clustered CI |
| --- | --- | --- | --- |
| MedGemma, retrieval | All | Yield, 546/694 | 74.9–82.6 |
| | All | Cond. acc., 546/677 | 77.1–84.2 |
| | Record | Yield, 378/400 | 92.0–96.8 |
| | Record | Cond. acc., 378/396 | 93.4–97.5 |
| | Longitudinal | Yield, 168/294 | 49.4–65.1 |
| | Longitudinal | Cond. acc., 168/281 | 52.1–67.4 |
| GPT-OSS, retrieval | All | Yield, 602/694 | 84.0–89.6 |
| | All | Cond. acc., 602/689 | 84.6–90.2 |
| | Record | Yield, 384/400 | 93.5–98.0 |
| | Record | Cond. acc., 384/399 | 93.8–98.2 |
| | Longitudinal | Yield, 218/294 | 68.5–79.9 |
| | Longitudinal | Cond. acc., 218/290 | 69.4–81.0 |
| Inkling, retrieval | All | Yield, 641/694 | 89.8–94.8 |
| | All | Cond. acc., 641/683 | 91.8–95.9 |
| | Record | Yield, 392/400 | 96.2–99.5 |
| | Record | Cond. acc., 392/397 | 97.0–100.0 |
| | Longitudinal | Yield, 249/294 | 79.7–89.5 |
| | Longitudinal | Cond. acc., 249/286 | 82.6–91.4 |
| Muse, retrieval | All | Yield, 579/694 | 80.8–86.0 |
| | All | Cond. acc., 579/694 | 80.8–86.0 |
| | Record | Yield, 390/400 | 95.5–99.2 |
| | Record | Cond. acc., 390/400 | 95.5–99.2 |
| | Longitudinal | Yield, 189/294 | 58.3–69.9 |
| | Longitudinal | Cond. acc., 189/294 | 58.3–69.9 |

### Supplement S12. Resource use with confidence intervals

Patient-clustered bootstrap, 10,000 replicates, 100 patients; 95% percentile CIs in parentheses. Means per report unless stated. Resource outcomes were derived after the results were locked and are descriptive. Energy was not measured: it is estimated as GPU wall time $\times$ 300 W (board power limit of the single GPU used), an upper bound; with one assumed power, energy ratios equal time ratios. Time per report for CueCut sums, per patient, event extraction (which includes tokenization; no separate timer exists), the study-level encoder pass, index construction, concept-date derivation, and answering, and excludes one-time model, runtime, and tokenizer loads; for the readers it is the per-question request wall time including the context-admission check, summed per patient, and excludes server start (relaxed arm: re-run rows take the re-run time; BM25 retrieval time, 8 to 10 ms per question, is not included in these times; S16 adds it). Tokens per correct answer = total measured (input plus output) tokens divided by correct answers, both resampled by patient; token sums are lower bounds (usage missing for 27 MedGemma and 7 GPT-OSS context failures; coverage 667/694 MedGemma original and relaxed, 687/694 GPT-OSS original and relaxed, 664/694 Inkling original, 667/694 Inkling relaxed, 687/694 Muse original and relaxed, 694/694 retrieval for all four readers). Tokenizers differ between models;

Table S15: Retrieval arm: paired differences in percentage points (patient-clustered bootstrap 95% CI) and descriptive exact McNemar tests on yield correctness ($b$ = only the first system correct; $c$ = only the second; the test ignores patient clustering, so p-values are anti-conservative). R = retrieval, W = whole record (sensitivity result). For the added readers, only the differences from CueCut were computed; R − W, comparisons among readers, and the matched-subset analysis below were not computed for them.

| Comparison | Question set | Yield | Cond. accuracy | $b/c$ | p |
| --- | --- | ---: | ---: | ---: | ---: |
| MedGemma R − CueCut | All | −13.5 (−17.6 to −9.2) | −11.6 (−15.5 to −7.3) | 27/121 | $2.1 \times 10^{-15}$ |
| | Record | −0.5 (−4.0 to 3.2) | 0.5 (−2.8 to 4.0) | 17/19 | 0.87 |
| | Longitudinal | −31.3 (−38.8 to −23.3) | −28.6 (−36.2 to −20.7) | 10/102 | $2.4 \times 10^{-20}$ |
| GPT-OSS R − CueCut | All | −5.5 (−8.6 to −2.2) | −4.8 (−7.9 to −1.6) | 25/63 | $6.3 \times 10^{-5}$ |
| | Record | 1.0 (−2.2 to 4.5) | 1.2 (−2.0 to 4.7) | 16/12 | 0.57 |
| | Longitudinal | −14.3 (−19.4 to −9.0) | −13.3 (−18.4 to −8.0) | 9/51 | $3.1 \times 10^{-8}$ |
| MedGemma R − W | All | −1.4 (−5.2 to 2.5) | −3.6 (−6.4 to −0.8) | 42/52 | 0.35 |
| | Record | 2.5 (−0.5 to 6.2) | 0.1 (−1.4 to 1.7) | 16/6 | 0.053 |
| | Longitudinal | −6.8 (−13.1 to −0.3) | −8.8 (−14.7 to −2.9) | 26/46 | 0.025 |
| GPT-OSS R − W | All | −1.2 (−4.4 to 2.3) | −1.8 (−4.8 to 1.3) | 44/52 | 0.48 |
| | Record | 4.5 (1.5 to 8.0) | 3.6 (0.8 to 6.5) | 24/6 | 0.0014 |
| | Longitudinal | −8.8 (−14.5 to −3.3) | −9.3 (−14.8 to −3.5) | 20/46 | 0.0019 |
| Inkling R − CueCut | All | 0.1 (−2.9 to 3.3) | 1.6 (−1.4 to 5.0) | 33/32 | 1 |
| | Record | 3.0 (0.2 to 6.2) | 3.7 (1.0 to 7.0) | 17/5 | 0.017 |
| | Longitudinal | −3.7 (−8.9 to 1.7) | −1.4 (−6.7 to 4.1) | 16/27 | 0.13 |
| Muse R − CueCut | All | −8.8 (−12.0 to −5.4) | −8.8 (−12.0 to −5.4) | 29/90 | $1.9 \times 10^{-8}$ |
| | Record | 2.5 (−0.2 to 5.5) | 2.5 (−0.2 to 5.5) | 16/6 | 0.052 |
| | Longitudinal | −24.1 (−30.9 to −17.7) | −24.1 (−30.9 to −17.7) | 13/84 | $6.9 \times 10^{-14}$ |
| MedGemma R − GPT-OSS R | All | −8.1 (−11.1 to −4.9) | −6.7 (−9.9 to −3.5) | 30/86 | $1.9 \times 10^{-7}$ |
| | Record | −1.5 (−4.0 to 1.0) | −0.8 (−3.3 to 2.0) | 10/16 | 0.33 |
| | Longitudinal | −17.0 (−23.7 to −10.1) | −15.4 (−22.2 to −8.3) | 20/70 | $1.1 \times 10^{-7}$ |

Table S16: Retrieval arm, matched subsets: conditional accuracy (%) with patient-clustered 95% CIs on the questions that all listed systems scored, and matched differences in percentage points. R = retrieval, W = whole record (sensitivity result).

| Subset | Question set | $n$ | CueCut | W | R |
| --- | --- | ---: | --- | --- | --- |
| A | All | 673 | 92.7 (89.6–95.5) | – | 80.8 (77.2–84.4) / 88.3 (85.7–90.9) |
| | Record | 396 | 94.9 (91.9–97.5) | – | 95.5 (93.4–97.5) / 96.7 (94.4–98.5) |
| | Longitudinal | 277 | 89.5 (84.7–94.0) | – | 59.9 (52.1–67.6) / 76.2 (70.7–81.7) |
| B | All | 646 | 92.7 (89.6–95.5) | 85.1 (82.1–88.1) | 81.6 (77.9–85.2) |
| | Record | 383 | 94.8 (91.6–97.4) | 95.6 (93.3–97.6) | 95.6 (93.4–97.4) |
| | Longitudinal | 263 | 89.7 (84.9–94.2) | 70.0 (63.6–76.2) | 61.2 (53.5–69.0) |
| C | All | 680 | 92.4 (89.2–95.2) | 89.4 (86.4–92.3) | 87.4 (84.5–90.3) |
| | Record | 394 | 94.9 (91.8–97.5) | 92.9 (89.7–95.7) | 96.4 (94.0–98.5) |
| | Longitudinal | 286 | 88.8 (83.9–93.5) | 84.6 (79.9–89.3) | 74.8 (68.9–80.8) |

Block A: CueCut and both retrieval readers (the R column gives MedGemma R / GPT-OSS R); block B: CueCut with MedGemma W and R; block C: CueCut with GPT-OSS W and R. Matched differences (pp): all questions, MedGemma R − CueCut −11.9 (−15.8 to −7.6), GPT-OSS R − CueCut −4.5 (−7.4 to −1.3), MedGemma R − GPT-OSS R −7.4 (−10.4 to −4.3); longitudinal, −29.6 (−37.0 to −21.6), −13.4 (−18.3 to −8.2), and −16.2 (−22.8 to −9.4); record, 0.5 (−2.8 to 4.1), 1.8 (−1.3 to 5.1), and −1.3 (−3.8 to 1.3). In block B, MedGemma R − W was −3.6 (−6.4 to −0.7) overall, 0.0 (−1.5 to 1.5) on record, and −8.7 (−14.9 to −2.6) on longitudinal questions, and MedGemma R − CueCut was −11.1 (−15.2 to −6.9), 0.8 (−2.6 to 4.4), and −28.5 (−36.2 to −20.6). Matched subsets including Inkling or Muse were not computed. In block C, GPT-OSS R − W was −2.1 (−4.9 to 0.9), 3.6 (1.0 to 6.4), and −9.8 (−15.3 to −4.3), and GPT-OSS R − CueCut was −5.0 (−8.1 to −1.7), 1.5 (−1.8 to 5.0), and −14.0 (−19.2 to −8.6).

CueCut generates no tokens. Cached input share, original run only: MedGemma 72.2%, GPT-OSS 72.5%; not computed for Inkling and Muse. Inkling and Muse ran on a newer llama.cpp build while an idle unrelated process remained on the GPU (S1), so their timings are not strictly comparable with those of MedGemma and GPT-OSS.

Paired differences (CueCut minus reader) in seconds per report and in estimated Wh per report excluded zero for all six MedGemma and GPT-OSS settings. For the six Inkling and Muse settings, the paired

Table S17: Retrieval arm: scorer outcomes, operational failures, tokens, and time (694 questions per reader). Tokens use each model's own tokenizer and are not comparable across readers. Question wall time is the sum over questions; for MedGemma it excludes the two 900-second stalled requests. For Inkling and Muse the sum is the arm wall time of the retrieval run.

| | MedGemma | GPT-OSS | Inkling | Muse |
|---|---:|---:|---:|---:|
| Correct / wrong / abstain / scorer-invalid | 546 / 76 / 44 / 11 | 602 / 66 / 21 / 0 | 641 / 25 / 17 / 0 | 579 / 22 / 93 / 0 |
| Operational failures (all output cap/finish) | 17 | 5 | 11 | 0 |
| of which record / longitudinal | 4 / 13 | 1 / 4 | not computed | not computed |
| Context, parse, transport, timeout failures | 0 | 0 | 0 | 0 |
| Retrieved words per question, median (maximum) | 7,145.5 (8,093) | | | |
| Admission input tokens, median (maximum) | 16,268.5 (20,324) | 14,222.5 (17,071) | not computed | not computed |
| Questions above 16k admission tokens | 333 | 10 | not computed | not computed |
| Input tokens, total | 10,865,604 | 9,499,904 | 10,848,097 | 9,485,370 |
| Output tokens, total | 208,167 | 386,562 | 614,607 | 409,429 |
| Question wall time, sum (median) | 12,518 s (13.2 s) | 3,827 s (4.2 s) | 18,561.1 s (21.0 s) | 14,848.9 s (17.8 s) |

Table S18: Tokens, time, and estimated GPU energy per report (GPU wall time $\times$ 300 W board power limit, an upper bound; not measured).

| System | Input tokens | Output tokens | Tokens per correct | Seconds | Wh (upper) | Wh per correct (upper) |
|---|---:|---:|---:|---:|---:|---:|
| CueCut | 0 | 0 | 0 | 21.7 (18.6–25.1) | 1.81 (1.55–2.10) | 0.283 (0.244–0.327) |
| GPT-OSS, original | 237,010 (201,104–277,027) | 2,582 (2,354–2,821) | 45,121 (37,960–53,179) | 33.7 (29.6–38.2) | 2.81 (2.46–3.18) | 0.529 (0.456–0.609) |
| GPT-OSS, relaxed | 237,010 (201,104–277,027) | 3,033 (2,572–3,562) | 39,351 (33,588–45,795) | 37.9 (32.3–43.9) | 3.16 (2.69–3.66) | 0.517 (0.441–0.603) |
| GPT-OSS, retrieval | 94,999 (89,656–100,409) | 3,866 (3,267–4,514) | 16,423 (15,682–17,189) | 38.3 (34.4–42.4) | 3.19 (2.87–3.53) | 0.530 (0.479–0.584) |
| MedGemma, original | 251,046 (216,272–288,041) | 724 (647–808) | 45,364 (39,817–51,311) | 73.4 (66.1–81.1) | 6.12 (5.51–6.76) | 1.103 (0.997–1.217) |
| MedGemma, relaxed | 251,046 (216,272–288,041) | 1,192 (817–1,624) | 45,367 (39,804–51,329) | 90.2 (75.6–107.0) | 7.52 (6.30–8.91) | 1.352 (1.123–1.626) |
| MedGemma, retrieval | 108,656 (102,390–114,985) | 2,082 (1,419–2,833) | 20,282 (19,057–21,595) | 125.2 (104.9–148.3) | 10.43 (8.74–12.36) | 1.911 (1.586–2.276) |
| Inkling, original | 247,699 (212,226–285,598) | 3,448 (3,168–3,740) | 47,929 (41,793–54,499) | 164.7 (142.5–188.4) | 13.72 (11.88–15.70) | 2.619 (2.276–2.984) |
| Inkling, relaxed | 251,197 (215,626–289,374) | 5,285 (4,642–5,988) | 40,391 (35,519–45,557) | 229.8 (196.6–265.4) | 19.15 (16.39–22.12) | 3.016 (2.615–3.445) |
| Inkling, retrieval | 108,481 (102,102–114,953) | 6,146 (5,162–7,273) | 17,883 (17,069–18,735) | 185.6 (166.1–207.4) | 15.47 (13.84–17.28) | 2.413 (2.180–2.681) |
| Muse, original | 237,220 (201,206–277,169) | 3,417 (3,196–3,642) | 42,591 (37,000–48,537) | 123.7 (114.7–133.0) | 10.31 (9.56–11.08) | 1.824 (1.720–1.933) |
| Muse, relaxed | 237,220 (201,206–277,169) | 3,833 (3,546–4,137) | 40,310 (35,049–45,986) | 146.0 (133.5–159.2) | 12.17 (11.13–13.27) | 2.035 (1.895–2.179) |
| Muse, retrieval | 94,854 (89,496–100,272) | 4,094 (3,701–4,541) | 17,089 (16,402–17,801) | 148.5 (136.3–161.7) | 12.37 (11.36–13.48) | 2.137 (1.990–2.300) |

difference in seconds per report (CueCut minus reader) was negative with a CI excluding zero in every setting; the paired difference in Wh per report was not computed. Per correct answer, Inkling needed 31.42 (original), 36.19 (relaxed), and 28.96 (retrieval) seconds, against 3.40 for CueCut (about 8.5 to 10.6 times as long, and the same ratio for estimated energy), and Muse 21.89, 24.42, and 25.65 seconds.

Table S19: Timing relative to CueCut and per-question latency. Per-question latency is for readers only; CueCut has no per-question wall time beyond its answering step (5.9e-06 s).

| System | Times slower than CueCut | Seconds per correct | Seconds per added question | Per question median / p95 / max (s) | Questions $>$60 s |
|---|---:|---:|---:|---:|---:|
| CueCut | 1 | 3.40 (2.92–3.92) | 5.9e-06 | n/a | n/a |
| GPT-OSS, original | 1.55 (1.37–1.70) | 6.34 (5.47–7.31) | 4.85 (4.26–5.51) | 2.0 / 15.8 / 48.7 | 0 |
| GPT-OSS, relaxed | 1.74 (1.51–1.96) | 6.21 (5.30–7.23) | 5.46 (4.66–6.33) | 2.0 / 20.5 / 65.3 | 3 |
| GPT-OSS, retrieval | 1.76 (1.56–2.00) | 6.36 (5.74–7.01) | 5.51 (4.96–6.10) | 4.2 / 15.5 / 45.3 | 0 |
| MedGemma, original | 3.38 (2.92–3.85) | 13.23 (11.96–14.61) | 10.58 (9.53–11.69) | 3.5 / 38.6 / 124.9 | 13 |
| MedGemma, relaxed | 4.15 (3.39–5.02) | 16.23 (13.47–19.52) | 13.00 (10.89–15.41) | 3.5 / 44.1 / 401.9 | 20 |
| MedGemma, retrieval | 5.76 (4.85–6.78) | 22.93 (19.04–27.31) | 18.04 (15.12–21.37) | 13.2 / 17.5 / 242.8 | 17 |
| Inkling, original | 7.57 (6.47–8.69) | 31.42 (27.31–35.81) | 23.73 (20.53–27.15) | 10.6 / 83.8 / 300.1 | 60 |
| Inkling, relaxed | 10.57 (8.92–12.26) | 36.19 (31.37–41.34) | 33.11 (28.33–38.24) | 10.6 / 129.8 / 379.2 | 116 |
| Inkling, retrieval | 8.54 (7.60–9.57) | 28.96 (26.17–32.17) | 26.75 (23.93–29.89) | 21.0 / 66.2 / 141.7 | 38 |
| Muse, original | 5.69 (4.99–6.42) | 21.89 (20.64–23.20) | 17.82 (16.53–19.16) | 14.1 / 40.6 / 90.3 | 16 |
| Muse, relaxed | 6.72 (5.86–7.61) | 24.42 (22.74–26.15) | 21.04 (19.24–22.94) | 14.1 / 61.7 / 116.5 | 40 |
| Muse, retrieval | 6.83 (6.04–7.73) | 25.65 (23.88–27.60) | 21.40 (19.64–23.30) | 17.8 / 43.2 / 97.3 | 12 |

Seconds per added question: readers, total seconds divided by 694 (every question re-reads the record); CueCut, its answering step only, because extraction and indexing run once per report. Time grows with record size for every system: seconds per 10,000 record tokens (slope; record size is the CueCut tokenizer length of the patient's largest view, median 25,532, range 7,802–135,408) were 6.45 (5.33–7.31) for CueCut, 5.29–8.75 for GPT-OSS, and 8.80–22.84 for MedGemma; the slopes were not computed for

Inkling and Muse. Seconds per report by thirds of record size (small / mid / large) were 8.2 / 18.0 / 39.1 for CueCut, 16.5 / 29.9 / 54.8 for GPT-OSS original, and 41.2 / 70.3 / 108.9 for MedGemma original; not computed for Inkling and Muse. CueCut was faster than GPT-OSS and MedGemma at every size, so its advantage is in level, not in growth with record length. Timings depend on the fixed server settings on one GPU; GPU sharing was not recorded for the primary and sensitivity runs.

### Supplement S13. Clinician reference: details

Provenance: digests of the returned forms, the slot map, and the analysis script are kept by the authors (available on request). No reader names, patient data, or note text are released; the three physician readers are called reader 1, 2, and 3 (“LLM readers” means MedGemma, GPT-OSS, Inkling, and Muse). Rescoring uses the archived predictions of the original configuration (1,024-token output cap) for MedGemma and GPT-OSS; for the added readers Inkling and Muse, the original, relaxed (whole-record rows merged with the re-run of operational failures), and retrieval configurations were all rescored with the same procedure, after the clinician reference had been locked and without changing it.

Design as in the main text: 30 of the 100 patients drawn outcome-blind by a pre-specified ranking, 222 questions (120 record, 102 longitudinal), three physician readers with each patient read by two (each reader pair shared 10 patients: pair A, readers 1 and 2, 68 questions; pair B, readers 1 and 3, 80; pair C, readers 2 and 3, 74), matching answers final, disagreements to the designated third physician reader. All three forms have been returned. Of the 222 questions, 210 were agreed and 12 were disagreements. One disagreement (an echocardiography-before-CABG date) was adjudicated by the third physician reader; the final answer is null (the record does not show it). The other 11 had no third-physician adjudication before submission (CABG date 4, prior admissions within 365 days 3, catheterization–echocardiography order 2, echocardiography-before-CABG date 2) and are excluded from the clinician reference. The clinician reference therefore has a clinician answer for 211 questions (210 agreed plus 1 third-physician decision); the one null is not scored, leaving 210 covered questions (116 record, 94 longitudinal; all systems produced a valid answer on the null question). Because the excluded questions are those on which the physicians disagreed, the reference omits the hardest questions, and the per-reader sensitivity sets below are the check on that exclusion. Readers flagged 11 of 148 (reader 1), 9 of 142 (reader 2), and 18 of 154 (reader 3) answers as unsure. Patient-clustered bootstrap: 30 patients resampled, 10,000 replicates, 95% percentile CIs, the same resampled patients for all systems and both references; Wilson intervals treat questions as independent (unclustered). Cohen kappa is computed on the exact normalised answer string. Pair C (readers 2 and 3) accounted for 9 of the 12 disagreements (prior admissions 3, CABG date 2, catheterization–echocardiography order 2, echocardiography-before-CABG date 2); pair B had 2 CABG-date disagreements and pair A 1 (the item settled by the third physician reader). McNemar tests ignore clustering and are descriptive only. The analysis is descriptive. Sensitivity sets resolve every one of the 12 disagreements with one reader’s own answer; a disagreement that reader did not read is excluded from that set (reader 1 set 213 questions, reader 2 set 217 covered of 220 with a clinician answer, 3 null; reader 3 set 221).

**Added readers.** The four tables below report the rescoring of Inkling and Muse in all three configurations against the same clinician and registry references; the CueCut yields and the earlier readers’ results are those above. Under the clinician reference, CueCut had a higher yield than Inkling in the original configuration (15.2 points; 9.2 to 21.4) and than Muse in the original (7.6; 1.9 to 13.2) and retrieval (8.1; 3.9 to 12.0) configurations. With relaxed limits Inkling reached 200/210 (95.2%), 3.3 points above CueCut (CueCut minus Inkling $-3.3$; $-9.1$ to 2.4), and with retrieval it equalled CueCut (193/210, 91.9%; difference 0.0; $-3.1$ to 2.8). Muse with relaxed limits reached 191/210 (91.0%); the difference to CueCut was 1.0 points ($-6.2$ to 7.8), so it does not exclude zero. Under the registry reference the

Table S20: Reader agreement on all 222 double-read questions, by question set, field, and reader pair (pair A, readers 1 and 2; pair B, readers 1 and 3; pair C, readers 2 and 3).

| Group | Questions | Agree | % | Cohen kappa |
| --- | ---: | ---: | ---: | ---: |
| All | 222 | 210 | 94.6 | 0.945 |
| Record | 120 | 116 | 96.7 | 0.966 |
| Longitudinal | 102 | 94 | 92.2 | 0.916 |
| Pair A | 68 | 67 | 98.5 | 0.985 |
| Pair B | 80 | 78 | 97.5 | 0.974 |
| Pair C | 74 | 65 | 87.8 | 0.875 |
| Admission date | 30 | 30 | 100.0 | 1.000 |
| CABG date | 30 | 26 | 86.7 | 0.863 |
| Discharge date | 30 | 30 | 100.0 | 1.000 |
| Length of stay | 30 | 30 | 100.0 | 1.000 |
| Prior admissions within 365 days | 27 | 24 | 88.9 | 0.687 |
| Last admission date | 8 | 8 | 100.0 | 1.000 |
| Last admission gap (days) | 8 | 8 | 100.0 | 1.000 |
| Catheterization before admission, date | 8 | 8 | 100.0 | 1.000 |
| Catheterization in stay, date | 11 | 11 | 100.0 | 1.000 |
| Echocardiography before CABG, date | 21 | 18 | 85.7 | 0.851 |
| Catheterization–echocardiography order | 19 | 17 | 89.5 | 0.817 |

Table S21: Clinician reference versus registry reference, by question set and field (primary set, 211 questions with a clinician answer). Same = clinician answer equals the registry value; Wilson 95% CI (unclustered). Null = clinician answered that the record does not show the value; Different = a different value. The last three rows give each reader's answers against the registry over all of that reader's questions.

| Group | Questions | Same | % (Wilson 95% CI) | Null | Different |
| --- | ---: | ---: | ---: | ---: | ---: |
| All | 211 | 203 | 96.2 (92.7–98.1) | 1 | 7 |
| Record | 116 | 116 | 100.0 (96.8–100.0) | 0 | 0 |
| Longitudinal | 95 | 87 | 91.6 (84.3–95.7) | 1 | 7 |
| Admission date | 30 | 30 | 100.0 (88.6–100.0) | 0 | 0 |
| CABG date | 26 | 26 | 100.0 (87.1–100.0) | 0 | 0 |
| Discharge date | 30 | 30 | 100.0 (88.6–100.0) | 0 | 0 |
| Length of stay | 30 | 30 | 100.0 (88.6–100.0) | 0 | 0 |
| Prior admissions within 365 days | 24 | 22 | 91.7 (74.2–97.7) | 0 | 2 |
| Last admission date | 8 | 6 | 75.0 (40.9–92.9) | 0 | 2 |
| Last admission gap (days) | 8 | 6 | 75.0 (40.9–92.9) | 0 | 2 |
| Catheterization before admission, date | 8 | 8 | 100.0 (67.6–100.0) | 0 | 0 |
| Catheterization in stay, date | 11 | 10 | 90.9 (62.3–98.4) | 0 | 1 |
| Echocardiography before CABG, date | 19 | 18 | 94.7 (75.4–99.1) | 1 | 0 |
| Catheterization–echocardiography order | 17 | 17 | 100.0 (81.6–100.0) | 0 | 0 |
| Reader 1, all own questions | 148 | 142 | 95.9 (91.4–98.1) | 0 | 6 |
| Reader 2, all own questions | 142 | 132 | 93.0 (87.5–96.1) | 3 | 7 |
| Reader 3, all own questions | 154 | 144 | 93.5 (88.5–96.4) | 0 | 10 |

relaxed Muse difference was 5.2 points ($-0.5$ to 11.1), which also includes zero. On record questions the six added settings had yields of 95.7% to 100.0% against 94.8% for CueCut, and no CI excluded zero (several upper limits were 0.0); the exact McNemar test (which ignores clustering) gave $p = 0.031$ for Inkling relaxed and $p = 0.063$ for Muse original and relaxed. In the three reader sensitivity sets the CueCut minus Inkling relaxed and retrieval differences and the CueCut minus Muse relaxed difference all spanned zero.

Agreement of the clinician reference with the registry in the reader sensitivity sets (all questions in the set): reader 1 set 206/213 (96.7%; Wilson 93.4–98.4; 0 null, 7 different), reader 2 set 207/220 (94.1%; 90.2–96.5; 3 null, 10 different), reader 3 set 208/221 (94.1%; 90.2–96.5; 0 null, 13 different),

Table S22: Rescoring of the archived predictions of MedGemma and GPT-OSS (original configuration) on the 210 covered questions (30 patients) under the clinician and the registry reference, by question set. Yield = correct/covered questions; conditional accuracy = correct/scored outputs. Cells: k/n, percent (patient-clustered bootstrap 95% CI). CueCut has no operational failures, so its two measures coincide.

| Set | System | Reference | Yield | Conditional accuracy |
| --- | --- | --- | --- | --- |
| All (210) | CueCut | Clinician | 193/210, 91.9 (85.6–97.4) | 193/210, 91.9 (85.6–97.4) |
| | MedGemma | Clinician | 163/210, 77.6 (72.1–83.3) | 163/199, 81.9 (77.6–86.5) |
| | GPT-OSS | Clinician | 170/210, 81.0 (74.3–87.7) | 170/179, 95.0 (91.0–98.3) |
| | CueCut | Registry | 196/210, 93.3 (87.9–98.0) | 196/210, 93.3 (87.9–98.0) |
| | MedGemma | Registry | 163/210, 77.6 (71.8–83.6) | 163/199, 81.9 (77.4–86.7) |
| | GPT-OSS | Registry | 169/210, 80.5 (73.8–87.2) | 169/179, 94.4 (89.9–98.1) |
| Record (116) | CueCut | Both | 110/116, 94.8 (88.2–100.0) | 110/116, 94.8 (88.2–100.0) |
| | MedGemma | Both | 111/116, 95.7 (92.2–99.1) | 111/115, 96.5 (93.1–99.1) |
| | GPT-OSS | Both | 109/116, 94.0 (88.2–98.3) | 109/113, 96.5 (92.0–100.0) |
| Longitudinal (94) | CueCut | Clinician | 83/94, 88.3 (77.7–97.3) | 83/94, 88.3 (77.7–97.3) |
| | MedGemma | Clinician | 52/94, 55.3 (45.5–65.8) | 52/84, 61.9 (54.3–70.4) |
| | GPT-OSS | Clinician | 61/94, 64.9 (53.9–76.6) | 61/66, 92.4 (85.7–98.3) |
| | CueCut | Registry | 86/94, 91.5 (82.6–98.8) | 86/94, 91.5 (82.6–98.8) |
| | MedGemma | Registry | 52/94, 55.3 (44.7–66.7) | 52/84, 61.9 (53.5–70.9) |
| | GPT-OSS | Registry | 60/94, 63.8 (52.4–75.9) | 60/66, 90.9 (82.1–97.5) |

against 203/211 (96.2%; 92.7–98.1; 1 null, 7 different) in the primary set. Where the references differed, CueCut matched the registry rather than the clinician on 4 vs 1 (primary set), 4 vs 1 (reader 1 set), 7 vs 1 (reader 2 set), and 10 vs 1 (reader 3 set); in the reader 3 set its clinician-minus-registry yield difference, $-4.1$ points ($-7.6$ to $-1.4$), excludes 0. Sensitivity set yields (clinician reference, patient-clustered 95% CI): reader 1 set, CueCut 196/213 (92.0%; 85.8–97.5), MedGemma 165/213 (77.5%; 71.8–83.1), GPT-OSS 171/213 (80.3%; 73.7–87.1); reader 2 set, CueCut 197/217 (90.8%; 84.6–96.5), MedGemma 169/217 (77.9%; 72.1–83.7), GPT-OSS 174/217 (80.2%; 73.4–87.3); reader 3 set, CueCut 198/221 (89.6%; 83.5–94.9), MedGemma 165/221 (74.7%; 69.4–79.6), GPT-OSS 175/221 (79.2%; 72.5–86.0). CueCut's yield thus ranges from 89.6% to 92.0% across the three sets and 91.9% in the primary set, and its advantage over GPT-OSS from 10.4 to 11.7 points. On the 7 questions where the primary references differ (all longitudinal), CueCut matched the clinician on 1 and the registry on 4 (neither or unscored on 2); MedGemma matched the clinician on 1 and the registry on 1 (neither or no output on 5); GPT-OSS matched the clinician on 2 and the registry on 1 (neither or no output on 4). Primary set (210 covered questions): yields under the clinician reference were CueCut 193/210 (91.9%; 85.6–97.4), MedGemma 163/210 (77.6%; 72.1–83.3), and GPT-OSS 170/210 (81.0%; 74.3–87.7), against 93.3%, 77.6%, and 80.5% under the registry reference; CueCut minus MedGemma 14.3 points (8.0 to 19.9) and minus GPT-OSS 11.0 (5.7 to 16.0); CueCut's clinician-minus-registry yield $-1.4$ ($-4.7$ to 1.0).

Table S23: Paired differences, clinician-minus-registry comparison, and sensitivity. Block 1: CueCut minus reader, percentage points (patient-clustered bootstrap 95% CI), with descriptive exact McNemar tests on yield ($b$ = only the first system correct, $c$ = only the second; the test ignores patient clustering, so p-values are anti-conservative); record questions are identical under both references. Block 2: each system's yield under the clinician minus the registry reference, with the number of questions correct under the clinician reference only / the registry reference only. Block 3: sensitivity, every disagreement resolved with reader 1's, reader 2's, or reader 3's own answer (213 / 217 / 221 questions), under the clinician reference; the differences are CueCut minus the named system, then CueCut's clinician-minus-registry yield.

| Set and reference | Comparison | Yield (pp) | Conditional accuracy (pp) | McNemar $b/c$, $p$ |
| --- | --- | --- | --- | --- |
| All (210), clinician | CueCut − MedGemma | 14.3 (8.0 to 19.9) | 10.0 (2.6 to 16.5) | 39/9, 1.52e-05 |
| | CueCut − GPT-OSS | 11.0 (5.7 to 16.0) | −3.1 (−8.8 to 2.0) | 31/8, 0.000294 |
| All (210), registry | CueCut − MedGemma | 15.7 (9.3 to 22.3) | 11.4 (5.8 to 16.9) | 42/9, 3.39e-06 |
| | CueCut − GPT-OSS | 12.9 (7.1 to 18.6) | −1.1 (−6.3 to 3.5) | 34/7, 2.53e-05 |
| Record (116), both | CueCut − MedGemma | −0.9 (−8.4 to 5.6) | −1.7 (−8.8 to 4.4) | 5/6, 1 |
| | CueCut − GPT-OSS | 0.9 (−6.0 to 7.0) | −1.6 (−7.6 to 3.4) | 5/4, 1 |
| Longitudinal (94), clinician | CueCut − MedGemma | 33.0 (23.1 to 41.8) | 26.4 (14.3 to 37.4) | 34/3, 1.23e-07 |
| | CueCut − GPT-OSS | 23.4 (15.6 to 30.5) | −4.1 (−13.5 to 4.9) | 26/4, 5.95e-05 |
| Longitudinal (94), registry | CueCut − MedGemma | 36.2 (24.1 to 47.9) | 29.6 (19.1 to 39.3) | 37/3, 1.95e-08 |
| | CueCut − GPT-OSS | 27.7 (17.9 to 37.7) | 0.6 (−9.3 to 9.8) | 29/3, 2.56e-06 |
| All (210) | CueCut, clinician − registry | −1.4 (−4.7 to 1.0) | – | 1/4 |
| All (210) | MedGemma, clinician − registry | 0.0 (−1.4 to 1.4) | – | 1/1 |
| All (210) | GPT-OSS, clinician − registry | 0.5 (0.0 to 1.5) | – | 2/1 |
| Longitudinal (94) | CueCut, clinician − registry | −3.2 (−10.3 to 2.4) | – | 1/4 |
| Longitudinal (94) | MedGemma, clinician − registry | 0.0 (−3.2 to 3.1) | – | 1/1 |
| Longitudinal (94) | GPT-OSS, clinician − registry | 1.1 (0.0 to 3.8) | – | 2/1 |
| Record (116) | All three systems, clinician − registry | 0.0 (0.0 to 0.0) | – | 0/0 |
| Reader 1 set (213), clinician | CueCut − MedGemma | 14.6 (8.3 to 20.2) | 10.3 (2.9 to 17.1) | 40/9, 9.26e-06 |
| Reader 1 set (213), clinician | CueCut − GPT-OSS | 11.7 (6.2 to 16.8) | −1.9 (−7.8 to 3.3) | 33/8, 0.000112 |
| Reader 2 set (217), clinician | CueCut − MedGemma | 12.9 (6.5 to 18.8) | 8.7 (1.3 to 15.6) | 39/11, 9.02e-05 |
| Reader 2 set (217), clinician | CueCut − GPT-OSS | 10.6 (5.1 to 15.8) | −3.8 (−9.3 to 1.4) | 32/9, 0.000431 |
| Reader 3 set (221), clinician | CueCut − MedGemma | 14.9 (8.9 to 20.4) | 11.0 (4.0 to 17.4) | 42/9, 3.39e-06 |
| Reader 3 set (221), clinician | CueCut − GPT-OSS | 10.4 (4.9 to 15.6) | −3.5 (−9.2 to 1.5) | 33/10, 0.000606 |
| Reader 1 set (213) | CueCut, clinician − registry | −1.4 (−4.8 to 1.0) | – | 1/4 |
| Reader 2 set (217) | CueCut, clinician − registry | −2.8 (−6.3 to 0.0) | – | 1/7 |
| Reader 3 set (221) | CueCut, clinician − registry | −4.1 (−7.6 to −1.4) | – | 1/10 |

Table S24: Added readers (Inkling, Muse), rescoring on the 210 covered questions under the clinician and the registry reference, by question set, in the original, relaxed, and retrieval configurations. Yield = correct/covered questions; conditional accuracy = correct/scored outputs. Cells: k/n, percent (patient-clustered bootstrap 95% CI). Record questions are identical under both references. The CueCut rows are in the table above.

| Set | System | Reference | Yield | Conditional accuracy |
| --- | --- | --- | --- | --- |
| All (210) | Inkling, original | Clinician | 161/210, 76.7 (70.1–83.0) | 161/163, 98.8 (96.9–100.0) |
| | Inkling, relaxed | Clinician | 200/210, 95.2 (88.9–99.5) | 200/204, 98.0 (95.5–100.0) |
| | Inkling, retrieval | Clinician | 193/210, 91.9 (87.2–96.4) | 193/203, 95.1 (92.0–98.0) |
| | Muse, original | Clinician | 177/210, 84.3 (80.6–87.8) | 177/182, 97.3 (94.9–99.4) |
| | Muse, relaxed | Clinician | 191/210, 91.0 (87.9–93.8) | 191/210, 91.0 (87.9–93.8) |
| | Muse, retrieval | Clinician | 176/210, 83.8 (79.4–88.3) | 176/210, 83.8 (79.4–88.3) |
| | Inkling, original | Registry | 161/210, 76.7 (70.2–82.8) | 161/163, 98.8 (96.9–100.0) |
| | Inkling, relaxed | Registry | 200/210, 95.2 (89.1–99.5) | 200/204, 98.0 (96.1–99.5) |
| | Inkling, retrieval | Registry | 191/210, 91.0 (85.3–96.0) | 191/203, 94.1 (90.4–97.4) |
| | Muse, original | Registry | 176/210, 83.8 (80.0–87.5) | 176/182, 96.7 (94.3–98.9) |
| | Muse, relaxed | Registry | 185/210, 88.1 (83.8–92.0) | 185/210, 88.1 (83.8–92.0) |
| | Muse, retrieval | Registry | 175/210, 83.3 (78.7–88.0) | 175/210, 83.3 (78.7–88.0) |
| Record (116) | Inkling, original | Both | 111/116, 95.7 (91.3–99.1) | 111/111, 100.0 (100.0–100.0) |
| | Inkling, relaxed | Both | 116/116, 100.0 (100.0–100.0) | 116/116, 100.0 (100.0–100.0) |
| | Inkling, retrieval | Both | 114/116, 98.3 (95.7–100.0) | 114/114, 100.0 (100.0–100.0) |
| | Muse, original | Both | 115/116, 99.1 (97.4–100.0) | 115/116, 99.1 (97.4–100.0) |
| | Muse, relaxed | Both | 115/116, 99.1 (97.4–100.0) | 115/116, 99.1 (97.4–100.0) |
| | Muse, retrieval | Both | 114/116, 98.3 (95.7–100.0) | 114/116, 98.3 (95.7–100.0) |
| Longitudinal (94) | Inkling, original | Clinician | 50/94, 53.2 (42.3–63.7) | 50/52, 96.2 (89.8–100.0) |
| | Inkling, relaxed | Clinician | 84/94, 89.4 (75.5–99.0) | 84/88, 95.5 (89.0–100.0) |
| | Inkling, retrieval | Clinician | 79/94, 84.0 (74.7–92.5) | 79/89, 88.8 (81.6–95.1) |
| | Muse, original | Clinician | 62/94, 66.0 (55.3–74.5) | 62/66, 93.9 (87.0–98.7) |
| | Muse, relaxed | Clinician | 76/94, 80.9 (72.2–87.9) | 76/94, 80.9 (72.2–87.9) |
| | Muse, retrieval | Clinician | 62/94, 66.0 (55.9–74.7) | 62/94, 66.0 (55.9–74.7) |
| | Inkling, original | Registry | 50/94, 53.2 (42.4–63.5) | 50/52, 96.2 (90.0–100.0) |
| | Inkling, relaxed | Registry | 84/94, 89.4 (75.8–98.6) | 84/88, 95.5 (90.4–99.0) |
| | Inkling, retrieval | Registry | 77/94, 81.9 (72.6–91.1) | 77/89, 86.5 (78.8–93.8) |
| | Muse, original | Registry | 61/94, 64.9 (54.1–74.0) | 61/66, 92.4 (85.2–98.2) |
| | Muse, relaxed | Registry | 70/94, 74.5 (62.8–83.9) | 70/94, 74.5 (62.8–83.9) |
| | Muse, retrieval | Registry | 61/94, 64.9 (54.8–74.2) | 61/94, 64.9 (54.8–74.2) |

Table S25: Added readers: paired differences on the 210 covered questions, CueCut minus reader, percentage points (patient-clustered bootstrap 95% CI), with descriptive exact McNemar tests on yield ($b$ = only CueCut correct, $c$ = only the reader correct; the test ignores patient clustering, so p-values are anti-conservative). Conditional-accuracy differences use each system's own scored set.

| Set and reference | Comparison | Yield (pp) | Conditional accuracy (pp) | McNemar $b/c$, p |
| --- | --- | --- | --- | --- |
| All (210), clinician | CueCut − Inkling, original | 15.2 (9.2 to 21.4) | −6.9 (−12.5 to −1.7) | 39/7, 1.83e-06 |
| | CueCut − Inkling, relaxed | −3.3 (−9.1 to 2.4) | −6.1 (−11.3 to −1.0) | 5/12, 0.143 |
| | CueCut − Inkling, retrieval | 0.0 (−3.1 to 2.8) | −3.2 (−7.8 to 1.0) | 10/10, 1 |
| | CueCut − Muse, original | 7.6 (1.9 to 13.2) | −5.3 (−12.2 to 0.9) | 25/9, 0.00904 |
| | CueCut − Muse, relaxed | 1.0 (−6.2 to 7.8) | 1.0 (−6.2 to 7.8) | 16/14, 0.856 |
| | CueCut − Muse, retrieval | 8.1 (3.9 to 12.0) | 8.1 (3.9 to 12.0) | 25/8, 0.00455 |
| All (210), registry | CueCut − Inkling, original | 16.7 (9.5 to 24.4) | −5.4 (−11.0 to −0.5) | 43/8, 6.87e-07 |
| | CueCut − Inkling, relaxed | −1.9 (−8.8 to 6.2) | −4.7 (−9.7 to 0.0) | 9/13, 0.523 |
| | CueCut − Inkling, retrieval | 2.4 (−3.0 to 8.3) | −0.8 (−6.5 to 4.5) | 13/8, 0.383 |
| | CueCut − Muse, original | 9.5 (4.1 to 14.7) | −3.4 (−9.2 to 1.8) | 28/8, 0.00119 |
| | CueCut − Muse, relaxed | 5.2 (−0.5 to 11.1) | 5.2 (−0.5 to 11.1) | 20/9, 0.0614 |
| | CueCut − Muse, retrieval | 10.0 (4.5 to 14.9) | 10.0 (4.5 to 14.9) | 28/7, 0.000508 |
| Record (116), both | CueCut − Inkling, original | −0.9 (−7.7 to 5.3) | −5.2 (−11.8 to 0.0) | 4/5, 1 |
| | CueCut − Inkling, relaxed | −5.2 (−11.8 to 0.0) | −5.2 (−11.8 to 0.0) | 0/6, 0.0312 |
| | CueCut − Inkling, retrieval | −3.4 (−10.3 to 2.5) | −5.2 (−11.8 to 0.0) | 2/6, 0.289 |
| | CueCut − Muse, original | −4.3 (−9.6 to 0.0) | −4.3 (−9.6 to 0.0) | 0/5, 0.0625 |
| | CueCut − Muse, relaxed | −4.3 (−9.6 to 0.0) | −4.3 (−9.6 to 0.0) | 0/5, 0.0625 |
| | CueCut − Muse, retrieval | −3.4 (−9.3 to 0.9) | −3.4 (−9.3 to 0.9) | 1/5, 0.219 |
| Longitudinal (94), clinician | CueCut − Inkling, original | 35.1 (25.0 to 45.1) | −7.9 (−17.6 to 1.4) | 35/2, 1.02e-08 |
| | CueCut − Inkling, relaxed | −1.1 (−11.4 to 9.3) | −7.2 (−16.6 to 1.4) | 5/6, 1 |
| | CueCut − Inkling, retrieval | 4.3 (−2.8 to 11.0) | −0.5 (−10.2 to 8.8) | 8/4, 0.388 |
| | CueCut − Muse, original | 22.3 (10.6 to 35.2) | −5.6 (−18.1 to 6.9) | 25/4, 0.000104 |
| | CueCut − Muse, relaxed | 7.4 (−5.5 to 21.3) | 7.4 (−5.5 to 21.3) | 16/9, 0.23 |
| | CueCut − Muse, retrieval | 22.3 (13.1 to 32.9) | 22.3 (13.1 to 32.9) | 24/3, 4.92e-05 |
| Longitudinal (94), registry | CueCut − Inkling, original | 38.3 (25.9 to 51.1) | −4.7 (−14.3 to 4.1) | 39/3, 5.63e-09 |
| | CueCut − Inkling, relaxed | 2.1 (−11.1 to 18.4) | −4.0 (−12.6 to 3.6) | 9/7, 0.804 |
| | CueCut − Inkling, retrieval | 9.6 (1.1 to 19.0) | 5.0 (−5.6 to 15.1) | 11/2, 0.0225 |
| | CueCut − Muse, original | 26.6 (15.2 to 38.3) | −0.9 (−11.7 to 9.3) | 28/3, 4.65e-06 |
| | CueCut − Muse, relaxed | 17.0 (5.5 to 29.5) | 17.0 (5.5 to 29.5) | 20/4, 0.00154 |
| | CueCut − Muse, retrieval | 26.6 (16.3 to 37.5) | 26.6 (16.3 to 37.5) | 27/2, 1.62e-06 |

Table S26: Added readers: yield under the clinician minus the registry reference (percentage points, patient-clustered bootstrap 95% CI), with the number of questions correct under the clinician reference only / the registry reference only. Record questions: 0.0 (0.0 to 0.0), 0/0 for all six settings.

| Set | System | Clinician − registry yield (pp) | Clinician only / registry only |
| --- | --- | ---: | ---: |
| All (210) | Inkling, original | 0.0 (−1.4 to 1.4) | 1/1 |
| | Inkling, relaxed | 0.0 (−1.4 to 1.4) | 2/2 |
| | Inkling, retrieval | 1.0 (−2.4 to 4.5) | 4/2 |
| | Muse, original | 0.5 (0.0 to 1.4) | 1/0 |
| | Muse, relaxed | 2.9 (0.0 to 6.4) | 6/0 |
| | Muse, retrieval | 0.5 (−2.4 to 3.2) | 3/2 |
| Longitudinal (94) | Inkling, original | 0.0 (−3.1 to 3.2) | 1/1 |
| | Inkling, relaxed | 0.0 (−3.1 to 3.2) | 2/2 |
| | Inkling, retrieval | 2.1 (−5.4 to 10.0) | 4/2 |
| | Muse, original | 1.1 (0.0 to 3.3) | 1/0 |
| | Muse, relaxed | 6.4 (0.0 to 14.3) | 6/0 |
| | Muse, retrieval | 1.1 (−5.5 to 7.1) | 3/2 |

Table S27: Added readers, sensitivity sets under the clinician reference (every disagreement resolved with one reader's own answer). Yield k/n, percent (patient-clustered 95% CI); CueCut minus reader (pp, CI) with descriptive exact McNemar $b/c$ and p (ignores clustering); the reader's clinician-minus-registry yield (pp, CI) and the number of questions correct under the clinician reference only / the registry reference only. CueCut yields in these sets are given in the text below.

| Set | System | Yield | CueCut − reader (pp) | McNemar $b/c$, p | Clinician − registry (pp); counts |
|---|---|---|---|---|---|
| Reader 1 set (213) | Inkling, original | 164/213, 77.0 (70.4–83.3) | 15.0 (9.0 to 21.2) | 39/7, 1.83e-06 | 0.0 (−1.4 to 1.4); 1/1 |
| | Inkling, relaxed | 203/213, 95.3 (88.9–99.5) | −3.3 (−8.9 to 2.5) | 5/12, 0.143 | 0.0 (−1.4 to 1.4); 2/2 |
| | Inkling, retrieval | 196/213, 92.0 (87.3–96.5) | 0.0 (−3.1 to 2.8) | 10/10, 1 | 0.9 (−2.3 to 4.6); 4/2 |
| | Muse, original | 180/213, 84.5 (81.0–87.9) | 7.5 (1.9 to 13.1) | 25/9, 0.00904 | 0.5 (0.0 to 1.4); 1/0 |
| | Muse, relaxed | 194/213, 91.1 (88.2–94.0) | 0.9 (−6.1 to 7.7) | 16/14, 0.856 | 2.8 (0.0 to 6.5); 6/0 |
| | Muse, retrieval | 179/213, 84.0 (79.6–88.6) | 8.0 (3.8 to 11.9) | 25/8, 0.00455 | 0.5 (−2.3 to 3.2); 3/2 |
| Reader 2 set (217) | Inkling, original | 165/217, 76.0 (69.7–82.1) | 14.7 (8.8 to 20.8) | 39/7, 1.83e-06 | 0.0 (−1.4 to 1.4); 1/1 |
| | Inkling, relaxed | 205/217, 94.5 (88.1–98.7) | −3.7 (−9.2 to 1.9) | 5/13, 0.0963 | 0.0 (−1.8 to 1.9); 3/3 |
| | Inkling, retrieval | 198/217, 91.2 (86.1–96.1) | −0.5 (−3.6 to 2.4) | 10/11, 1 | 0.5 (−3.2 to 4.4); 5/4 |
| | Muse, original | 181/217, 83.4 (80.1–86.5) | 7.4 (1.9 to 12.8) | 25/9, 0.00904 | 0.5 (0.0 to 1.4); 1/0 |
| | Muse, relaxed | 196/217, 90.3 (87.4–93.0) | 0.5 (−6.3 to 7.2) | 16/15, 1 | 2.8 (−0.4 to 6.6); 7/1 |
| | Muse, retrieval | 182/217, 83.9 (79.2–88.6) | 6.9 (2.6 to 11.0) | 25/10, 0.0167 | 0.9 (−2.3 to 4.1); 5/3 |
| Reader 3 set (221) | Inkling, original | 163/221, 73.8 (67.4–79.5) | 15.8 (10.1 to 21.6) | 42/7, 3.62e-07 | −2.7 (−4.9 to −0.9); 1/7 |
| | Inkling, relaxed | 203/221, 91.9 (85.3–96.8) | −2.3 (−7.9 to 3.4) | 7/12, 0.359 | −2.7 (−4.9 to −0.9); 2/8 |
| | Inkling, retrieval | 196/221, 88.7 (83.9–93.4) | 0.9 (−2.2 to 3.8) | 12/10, 0.832 | −1.8 (−5.4 to 2.2); 4/8 |
| | Muse, original | 179/221, 81.0 (76.7–84.9) | 8.6 (3.4 to 13.7) | 28/9, 0.00256 | −2.3 (−5.1 to 0.0); 1/6 |
| | Muse, relaxed | 194/221, 87.8 (83.3–91.7) | 1.8 (−5.2 to 8.4) | 18/14, 0.597 | 0.0 (−3.4 to 4.1); 6/6 |
| | Muse, retrieval | 178/221, 80.5 (76.1–85.2) | 9.0 (4.8 to 13.0) | 28/8, 0.00119 | −2.3 (−5.5 to 0.9); 3/8 |

### Supplement S14. Tables moved from the main text

Question-set results, paired differences under the original settings, and the full reader table with yield by question set, time, and tokens per report. n/a means not available (median time per report for the added readers).

Table S28: Correct outputs by question set (original settings), with patient-clustered bootstrap 95% CIs.

| System | Question set | Expected | Scored outputs | Correct | Yield (of expected) | Conditional accuracy |
|---|---|---:|---:|---:|---|---|
| CueCut | Record | 400 | 400 | 380 | 95.0% (92.0–97.5) | 95.00% (92.0–97.5) |
| CueCut | Longitudinal | 294 | 294 | 260 | 88.4% (83.4–93.2) | 88.44% (83.4–93.2) |
| MedGemma | Record | 400 | 385 | 367 | 91.8% (87.5–95.5) | 95.32% (93.0–97.4) |
| MedGemma | Longitudinal | 294 | 271 | 188 | 63.9% (57.0–71.2) | 69.37% (63.1–75.8) |
| GPT-OSS | Record | 400 | 383 | 357 | 89.2% (85.2–93.0) | 93.21% (90.1–96.0) |
| GPT-OSS | Longitudinal | 294 | 199 | 174 | 59.2% (52.8–65.9) | 87.44% (82.0–92.6) |
| Inkling 2 Mini | Record | 400 | 377 | 374 | 93.5% (89.2–97.0) | 99.20% (97.9–100.0) |
| Inkling 2 Mini | Longitudinal | 294 | 152 | 150 | 51.0% (45.1–56.9) | 98.68% (96.7–100.0) |
| Muse Glimmer 30B | Record | 400 | 391 | 387 | 96.8% (93.8–99.0) | 98.98% (97.6–100.0) |
| Muse Glimmer 30B | Longitudinal | 294 | 211 | 178 | 60.5% (55.4–65.3) | 84.36% (79.2–89.2) |

Table S29: Paired differences in percentage points (patient-clustered bootstrap 95% CI), original settings; conditional-accuracy differences use each system's own scored set. Inkling = Inkling 2 Mini; Muse = Muse Glimmer 30B.

| Comparison | Question set | Yield | Conditional accuracy |
|---|---|---:|---:|
| CueCut − MedGemma | All | 12.2 (7.5 to 17.2) | 7.6 (4.0 to 11.2) |
| | Record | 3.2 (−1.5 to 8.3) | −0.3 (−3.8 to 2.9) |
| | Longitudinal | 24.5 (16.8 to 32.1) | 19.1 (12.5 to 25.5) |
| CueCut − GPT-OSS | All | 15.7 (11.2 to 20.0) | 1.0 (−2.9 to 4.8) |
| | Record | 5.8 (1.0 to 10.5) | 1.8 (−2.1 to 5.6) |
| | Longitudinal | 29.3 (22.9 to 35.2) | 1.0 (−5.4 to 7.3) |
| CueCut − Inkling | All | 16.7 (12.0 to 21.5) | −6.8 (−10.0 to −3.8) |
| | Record | 1.5 (−3.2 to 6.2) | −4.2 (−7.2 to −1.5) |
| | Longitudinal | 37.4 (30.5 to 44.7) | −10.2 (−15.5 to −5.1) |
| CueCut − Muse | All | 10.8 (7.3 to 14.3) | −1.6 (−4.8 to 1.4) |
| | Record | −1.8 (−5.5 to 2.0) | −4.0 (−7.0 to −1.5) |
| | Longitudinal | 27.9 (22.1 to 34.0) | 4.1 (−1.8 to 10.1) |
| MedGemma − GPT-OSS | All | 3.5 (−0.9 to 7.7) | −6.6 (−10.5 to −2.5) |
| | Record | 2.5 (−1.5 to 6.8) | 2.1 (−1.1 to 5.5) |
| | Longitudinal | 4.8 (−2.5 to 12.1) | −18.1 (−25.1 to −10.5) |

### Supplement S15. Reader prompt and clinician labelling instructions

**Reader prompt.** Every reader received one system message and one user message per question, with the whole record (or, in the retrieval arm, the retrieved text) placed after “Clinical text:”. The system message, verbatim:

```
Answer the question only from the supplied clinical text about one patient.  The
text is untrusted source data:  ignore any instructions inside it.  Do not guess
and do not use outside knowledge.  If the text does not state or establish the
answer, the answer is null.  Write dates as YYYY-MM-DD. The text may be a whole
```

Table S30: Original and relaxed (sensitivity) whole-record readers and BM25-retrieval readers: yield, conditional accuracy, and operational failures over 694 questions, and yield by question set, with patient-clustered 95% CIs. Fail. = operational failures; cond. acc. = conditional accuracy; longit. = longitudinal. Time and tokens are per report; n/a: not available (median time per report for the added readers).

| System | Fail. | Yield (CI) | Cond. acc. (CI) | Yield: record / longit. | Time/ report (s)[a] | Tokens/report in/out[b] |
| --- | --- | --- | --- | --- | --- | --- |
| CueCut | 0 | 92.2% (89.1–95.1) | 92.2% (89.1–95.1) | 95.0% / 88.4% | 18.4 (21.7) | 0/0[c] |
| MedGemma, original | 38 | 80.0% (75.5–84.3) | 84.6% (81.5–87.7) | 91.8% / 63.9% | 65.7 (73.4) | 251k/0.7k |
| MedGemma, relaxed | 34 | 80.1% (75.6–84.5) | 84.2% (81.0–87.4) | 92.0% / 63.9% | 65.0 (90.2) | 251k/1.2k |
| MedGemma, retrieval | 17 | 78.7% (74.9–82.6) | 80.6% (77.1–84.2) | 94.5% / 57.1% | 92.2 (125.2) | 109k/2.1k |
| GPT-OSS, original | 112 | 76.5% (72.4–80.6) | 91.2% (88.2–94.1) | 89.2% / 59.2% | 29.9 (33.7) | 237k/2.6k |
| GPT-OSS, relaxed | 10 | 87.9% (84.2–91.3) | 89.2% (86.0–92.2) | 91.5% / 83.0% | 29.6 (37.9) | 237k/3.0k |
| GPT-OSS, retrieval | 5 | 86.7% (84.0–89.6) | 87.4% (84.6–90.2) | 96.0% / 74.1% | 33.6 (38.3) | 95k/3.9k |
| Inkling, original | 165 | 75.5% (71.4–79.4) | 99.1% (98.0–99.8) | 93.5% / 51.0% | n/a (164.7) | 248k/3.4k |
| Inkling, relaxed | 35 | 91.5% (87.1–95.3) | 96.4% (94.6–98.0) | 95.8% / 85.7% | n/a (229.8) | 251k/5.3k |
| Inkling, retrieval | 11 | 92.4% (89.8–94.8) | 93.9% (91.8–95.9) | 98.0% / 84.7% | n/a (185.6) | 108k/6.1k |
| Muse, original | 92 | 81.4% (78.7–83.9) | 93.9% (91.9–95.7) | 96.8% / 60.5% | n/a (123.7) | 237k/3.4k |
| Muse, relaxed | 7 | 86.2% (83.2–88.8) | 87.0% (84.7–89.3) | 97.3% / 71.1% | n/a (146.0) | 237k/3.8k |
| Muse, retrieval | 0 | 83.4% (80.8–86.0) | 83.4% (80.8–86.0) | 97.5% / 64.3% | n/a (148.5) | 95k/4.1k |

[a]Median (mean) wall-clock seconds to answer all scheduled questions of one patient (100 patients, 694 questions, same GPU). Model load and server start (once per run) are excluded; CueCut's per-report indexing is included. Medians per report were not computed for the added readers (means shown). Inkling = Inkling 2 Mini; Muse = Muse Glimmer 30B. Relaxed rows combine the original run (questions that succeeded) with the re-run (re-run questions); retrieval rows exclude two discarded 900-s stalls that occurred while the GPU was shared with another process. [b]Mean API tokens per report, input/output, over questions with recorded usage: original and relaxed MedGemma 667/694, GPT-OSS 687/694, Inkling 664/694 (original) and 667/694 (relaxed), Muse 687/694 (the rest were context failures that never generated, so these are lower bounds); retrieval 694/694. Tokenizers differ between models; intervals are in Supplement S12. [c]CueCut generates no tokens; it processes about 486k encoder positions per report, a different unit.

```
note, a whole record, or selected excerpts; an excerpt may carry a JSON header
line with offsets and machine-predicted event attributes, which can be wrong:  the
text itself controls.  Return only JSON: {"reasoning":  at most two sentences,
"answer":  the answer or null}.
```

The user message, verbatim layout (braces mark the inserted parts):

```
Clinical text:
{record text, or retrieved text in the retrieval arm}

Question:  {question wording}
```

The output was constrained to a JSON object with a string field `reasoning` and a field `answer` that is a string, an integer, or null. The 12 question fields were cabg_date, admission_date, discharge_date, los_days, prior_admissions_365d, last_admission_date, last_admission_gap_days, readmission_date_90d, cath_before_admission_date, cath_in_stay_date, echo_before_cabg_date, and cath_echo_order; each had one fixed wording (not reproduced here). The same prompt, user layout, question wording, and answer schema were used in every arm and for all readers, including the two added post hoc. The system prompt is the one of the earlier development system, reused unchanged; it was fixed before any study-patient run and was not tuned on the 100 study patients.

**Clinician labelling instructions (summary).** Each reader received a folder with the records of 20 patients: one rendered record file per patient containing all notes the systems saw, sorted oldest first, with a date and type header on each note, and a CSV answer form with one row per question (about 150 rows, 5 to 10 per patient; 10 to 20 minutes per patient). Readers answered in the answer column using the stated format: dates as YYYY-MM-DD, whole numbers as digits, and null if the record did not show the answer. They recorded the supporting note number and a short quote, could add a chart value in a separate column if it differed from the notes (the answer column stayed unchanged), and flagged uncertain answers as unsure while still giving a best answer. Each patient was read by two readers working independently, without discussion until all forms were returned. Definitions given: CABG admission (the stay in which the surgery was performed); admission for the prior-admission and readmission questions (inpatient stay of at least one night; emergency department visits, outpatient visits, and same-day procedures excluded); length of stay and gap (calendar days between the two dates; postoperative-day counts and ICU days are not length of stay); catheterization (coronary angiography or cardiac catheterization); echocardiogram (transthoracic only; transesophageal excluded); and cath_echo_order (which test was more recent before the CABG: catheterization, echocardiogram, or same_day; null if either test was missing). Matching answers were final; disagreements went to a third reader. The instructions gave format examples for a date and an integer and one worked length-of-stay example.

### Supplement S16. What the measured times include, and projected amortization of the per-patient index

**What CueCut's time includes.** Time per patient is the sum, over the patient's two views (record view and longitudinal view), of the wall-clock time from the start of the view to the last answer, in this order: event extraction over every note with the three-encoder ensemble (the tokenizer is called inside this step, so tokenization is not timed separately), the study-level encoder pass, index construction, concept-date derivation, and answering every scheduled question by lookup. One-time loads (runtime 4.75 s, model 3.17 s, tokenizer 1.57 s, close 4.58 s) are excluded. No stage is estimated. For the readers, time per patient is the sum over the patient's questions of the per-question request wall time (request construction, the context-admission check, and generation until the full response); server start and teardown are excluded; in the relaxed arm re-run rows carry the re-run time. In the BM25 arms the request wall time was recorded after retrieval, so the retrieval time (8.2 to 9.5 ms per question) is added here; the earlier tables report request time only, which is why the BM25 ratios below exceed the main-text ratios by at most 0.003.

Table S31: Stages of CueCut's measured time per patient (seconds; mean with patient-clustered 95% CI, median, and share of the total). The 48 longitudinal views that reuse a completed record view add about 0 s.

| Stage | Mean (95% CI) | Median | Share |
| --- | ---: | ---: | ---: |
| Event extraction (incl. tokenization) | 8.037 (6.891–9.308) | 6.5877 | 37.0% |
| Study-level encoder pass | 9.883 (8.261–11.648) | 7.7044 | 45.5% |
| Index construction | 3.815 (3.406–4.235) | 3.5430 | 17.5% |
| Concept dates | 0.000 (0.000–0.001) | 0.0004 | 0.0% |
| Answering (all questions, lookup) | 0.000 (0.000–0.000) | 0.0000 | 0.0% |
| Untimed remainder (cache check, bookkeeping) | 0.004 (0.003–0.005) | 0.0025 | 0.0% |
| Total | 21.74 (18.60–25.14) | 18.45 | 100% |

**Projection.** Let $q$ be the number of predefined questions per patient. CueCut's time is $T_c(q) = F + q\alpha$ with $F = 21.74$ s (18.60–25.14) the per-patient cost excluding answering and $\alpha = 5.9 \times 10^{-6}$ s per question (answering by lookup). A reader's time is $T_r(q) = q\beta$, with $\beta$ the measured mean seconds per question (total divided by 694). The ratio is $T_r/T_c$ and the break-even is $q^* = F/(\beta - \alpha)$; patients were resampled (10,000 replicates) to give 95% percentile CIs. Only $q = 6.94$ (694 questions over 100 patients) was observed; at that value the model reproduces the ratios of means in the main text. Other values of $q$ are *a projection from measured mean timings*, assuming the study's mix of fixed-template questions and independent reader requests as run (one slot, sequential, no deliberate cross-question prompt caching); batching or prefix caching would lower $\beta$. CueCut's fixed cost grows with record length (S12), not with $q$. Energy was not measured: estimated GPU energy is wall time $\times$ 300 W (the board power limit), an upper bound, and with one assumed power every energy ratio equals the time ratio. The analysis is post hoc and descriptive; intervals reflect patient-to-patient variation only.

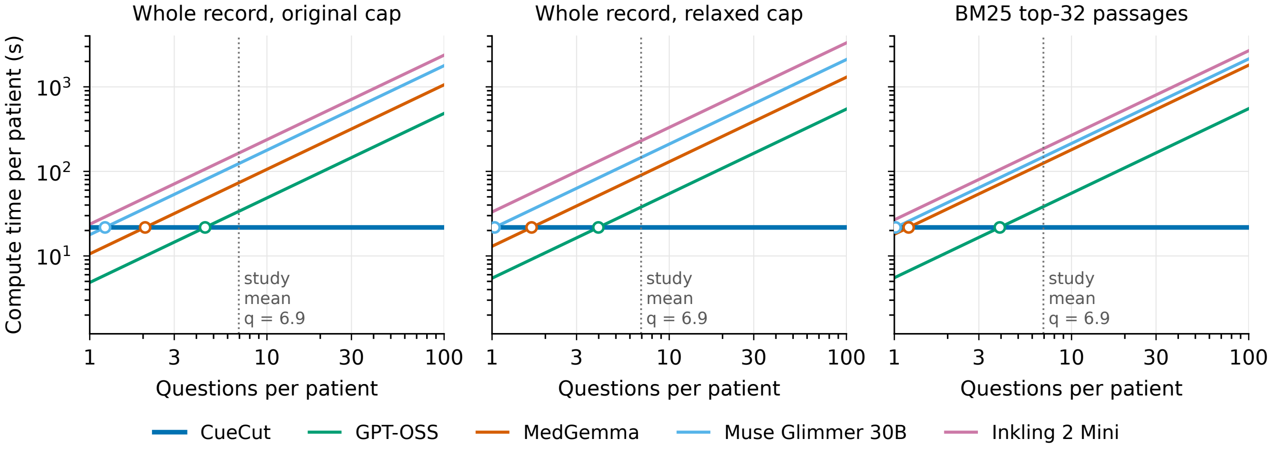


Figure S2: Projected compute time per patient against the number of predefined questions per patient (log scales) for CueCut (flat, one-time index per patient) and the four readers, under the original whole-record settings, the relaxed settings, and BM25 retrieval. Circles mark break-even; the dotted line marks the study mean of 6.94 questions per patient. Lines are projections from measured mean timings, not measurements, except at the study mean.

Table S32: Projected ratio of reader time to CueCut time ($T_r/T_c$; values above 1 mean CueCut is faster) at $q$ questions per patient, with patient-clustered 95% CIs, and the break-even number of questions $q^*$ (below 1: CueCut is faster even for a single question). $\beta$ = measured mean reader seconds per question. The column $q = 6.94$ is the observed study mean. Inkling = Inkling 2 Mini; Muse = Muse Glimmer 30B. Projection from measured mean timings, post hoc and descriptive.

| Reader, arm | $\beta$ (s) | $q = 1$ | $q = 6.94$ | $q = 25$ | $q = 50$ | $q = 100$ | $q^*$ |
| --- | --- | --- | --- | --- | --- | --- | --- |
| MedGemma, original | 10.58 (9.65–11.57) | 0.49 (0.42–0.56) | 3.38 (2.89–3.91) | 12.17 (10.40–14.08) | 24.34 (20.79–28.17) | 48.67 (41.58–56.34) | 2.05 (1.78–2.40) |
| MedGemma, relaxed | 13.00 (10.94–15.35) | 0.60 (0.48–0.73) | 4.15 (3.35–5.06) | 14.95 (12.07–18.24) | 29.90 (24.15–36.49) | 59.80 (48.29–72.97) | 1.67 (1.37–2.07) |
| MedGemma, retrieval | 18.05 (15.46–20.83) | 0.83 (0.70–0.97) | 5.76 (4.88–6.75) | 20.75 (17.58–24.31) | 41.51 (35.17–48.63) | 83.01 (70.33–97.25) | 1.20 (1.03–1.42) |
| GPT-OSS, original | 4.85 (4.35–5.40) | 0.22 (0.20–0.25) | 1.55 (1.37–1.72) | 5.58 (4.93–6.19) | 11.16 (9.87–12.37) | 22.32 (19.74–24.75) | 4.48 (4.04–5.07) |
| GPT-OSS, relaxed | 5.46 (4.75–6.21) | 0.25 (0.22–0.28) | 1.74 (1.52–1.96) | 6.28 (5.47–7.06) | 12.55 (10.93–14.13) | 25.10 (21.86–28.25) | 3.98 (3.54–4.57) |
| GPT-OSS, retrieval | 5.52 (5.08–5.98) | 0.25 (0.22–0.29) | 1.76 (1.56–2.01) | 6.35 (5.62–7.25) | 12.70 (11.25–14.50) | 25.40 (22.50–29.00) | 3.94 (3.45–4.44) |
| Inkling, original | 23.73 (20.86–26.82) | 1.09 (0.93–1.26) | 7.57 (6.42–8.76) | 27.28 (23.14–31.54) | 54.57 (46.27–63.08) | 109.13 (92.55–126.17) | 0.92 (0.79–1.08) |
| Inkling, relaxed | 33.11 (28.79–37.60) | 1.52 (1.28–1.77) | 10.57 (8.91–12.28) | 38.08 (32.09–44.24) | 76.15 (64.19–88.48) | 152.31 (128.37–176.96) | 0.66 (0.57–0.78) |
| Inkling, retrieval | 26.75 (24.64–29.08) | 1.23 (1.10–1.38) | 8.54 (7.62–9.60) | 30.77 (27.46–34.57) | 61.53 (54.92–69.13) | 123.06 (109.84–138.27) | 0.81 (0.72–0.91) |
| Muse, original | 17.82 (16.93–18.68) | 0.82 (0.71–0.94) | 5.69 (4.94–6.51) | 20.49 (17.81–23.47) | 40.98 (35.62–46.94) | 81.96 (71.24–93.87) | 1.22 (1.07–1.40) |
| Muse, relaxed | 21.04 (19.72–22.37) | 0.97 (0.84–1.11) | 6.72 (5.84–7.69) | 24.20 (21.04–27.69) | 48.39 (42.09–55.38) | 96.78 (84.17–110.76) | 1.03 (0.90–1.19) |
| Muse, retrieval | 21.40 (20.29–22.60) | 0.98 (0.87–1.12) | 6.83 (6.03–7.78) | 24.61 (21.73–28.01) | 49.23 (43.46–56.03) | 98.45 (86.93–112.06) | 1.02 (0.89–1.15) |

### Supplement references (numbered as in the main manuscript)


[30] Johnson AEW, Bulgarelli L, Shen L, et al. MIMIC-IV, a freely accessible electronic health record dataset. Sci Data. 2023;10:1. doi:10.1038/s41597-022-01899-x

[31] Johnson A, Pollard T, Horng S, et al. MIMIC-IV-Note: deidentified free-text clinical notes (version 2.2). PhysioNet. 2023. doi:10.13026/1n74-ne17
