## Supplementary material for "CueCut: Non-Generative Event-Based Retrieval for Efficient Clinical Information Extraction from Longitudinal Health Records": TRIPOD-LLM checklist


**Modules.** Research design: *LLM evaluation* (E) only; the study is a retrospective evaluation of existing, locally run large language models (LLMs) and does not develop, fine-tune, prompt-engineer, or deploy an LLM, so the items restricted to LLM methods (M), de novo LLM development (D), and LLM evaluation in healthcare settings (H) are marked NA unless the information is reported anyway. LLM task: closed-ended question answering over clinical notes with abstention (a date or an integer per question), ticked as *information retrieval* (IR) and *long-form question answering* (QA) as the closest categories; it is not outcome forecasting, classification, summarization, documentation generation, or machine translation. The non-generative comparator (CueCut) is not an LLM; its description is noted where relevant. Section numbers refer to the submitted manuscript (sections 1–5 and the unnumbered declarations) and to its supplement (S1–S16). “Reported” is Yes, No, or NA; a short justification is given for every No and NA.

| Item | Item (abridged) | Reported | Location / note |
| --- | --- | --- | --- |
| **Title** | | | |
| 1 | Identify the study as developing, fine-tuning, and/or evaluating an LLM, specifying the task, target population, and outcome. | No | Title names the task (predefined temporal questions) and population (coronary artery bypass records) but not the comparison with LLM readers, which is in the Abstract (Objective, Methods). |
| **Abstract** | | | |
| 2 | TRIPOD-LLM for Abstracts (2a–2l): context, objectives, setting, data, LLM names and versions, task, evaluation set and endpoint, results, implications, registration. | Yes | Abstract (Background, Objective, Methods, Results, Conclusions). LLM names given; pinned versions in 2.4 Systems and Supplement S1; registration (2l, H-only) not applicable. |
| **Introduction** | | | |
| 3a | Healthcare context/use case and rationale for evaluating the LLM, with references to existing approaches. | Yes | 1 Introduction; Summary table. |
| 3b | (E, H) Target population and intended use of the LLM in the care pathway, including intended users. | Yes | Population (CABG registry patients) in 1 Introduction and 2.1; intended use and users in 4 Discussion (research prototype for informatics researchers, not for clinical or autonomous use without prospective validation and oversight). |

continued on next page

[*] Gallifant J, Afshar M, Ameen S, et al. The TRIPOD-LLM reporting guideline for studies using large language models. Nat Med 2025;31:60–69. doi:10.1038/s41591-024-03425-5. Item numbers and wording (abridged) follow the fillable checklist (Supplementary Table 2) distributed at tripod-statement.org.

| Item | Item (abridged) | Reported | Location / note |
| --- | --- | --- | --- |
| 4 | Study objectives, including whether the study is development, fine-tuning, or validation. | Yes | Abstract (Objective); 1 Introduction, last paragraph; evaluation only. |
| **Methods: data** | | | |
| 5a | Sources of data separately for training, tuning, and evaluation, with rationale. | Yes | 2.1 Design, cohort, and training provenance (registry-linked institutional notes; CueCut development split; readers had no task-specific tuning, pretraining exposure unknown, 4.1 item 2); Supplement S3, S5. |
| 5b | Relevant data points and a quantitative and qualitative description of their distribution (source, languages, countries). | No | Question counts and sets (2.1, 2.2) and record size in tokens (3.7, S10) are given; no distribution of patient or note characteristics and no language statement. |
| 5c | Dates of the oldest and newest text used in development and evaluation. | No | Note dates not reported for the development split or the evaluation cohort (only that the added readers were released after the notes were written, 2.4). |
| 5d | Data pre-processing and quality checking, including similarity across corpora, institutions, and socio-demographic groups. | Yes | 2.1 (pre-specified outcome-blind ranking), 2.5 Reader settings (record rendering and context admission), 2.7 and S11 (windowing, BM25), 2.2 (reference corroboration by ADT); no socio-demographic breakdown. |
| 5e | Handling of missing and imbalanced data and reasons for omitting any data. | Yes | 2.8 Denominators and endpoints (operational failures never converted), 2.3 (clinician null excluded), S2 (incomplete readers excluded), S10 and S12 (missing telemetry rows). |
| **Methods: analytical methods** | | | |
| 6a | LLM name, version, and last date of training. | No | Names, publishers, and pinned Hugging Face revisions and file hashes in 2.4 Systems and Supplement S1; training cut-off dates reported in S1 only for the two readers whose model documents state one (GPT-OSS, June 2024; Muse, January 4, 2026); the MedGemma technical report and the Inkling model card state none. |
| 6b | (M, D) LLM development process: architecture, training, fine-tuning, alignment. | NA | No LLM was developed or tuned. The non-LLM CueCut system's architecture, provenance, and training data are in 2.1, 2.4, S1, and S5. |
| 6c | (M, D, E) How text was generated: prompt engineering, consistency of outputs, inference settings (seed, temperature, max tokens, penalties). | Yes | 2.5 Reader settings; 2.6; 2.7; Supplement S1 (temperature 0, fixed seed, context 131,072, output cap 1,024/8,192, one slot, JSON-schema output, reasoning settings, chat template); one run per arm; no repeated-sampling consistency check was done. Prompt text in Supplement S15 (see 9a). |
| 6d | Initial and post-processed output of the LLM. | Yes | S1 (JSON fields reasoning and answer); 2.2 and 2.8 (exact date or integer, null as abstention, unparseable as invalid; operational failures unscored). |
| 6e | (C, OF) Classification details, probabilities, thresholds. | NA | Not a classification or forecasting task; no probabilities or thresholds. |
| **Methods: LLM output** | | | |
| 7a | (QA, IR, DG, SS, MT) Metrics capturing output quality against gold standards. | Yes | 2.8 Denominators and endpoints (yield, conditional accuracy); 2.2 Reference standard and questions; 2.3 Clinician reference; 2.9 Uncertainty. |
| 7b | (E, H) Relevance of the outcome metrics to the downstream task at deployment and correlation with human evaluation. | No | Relevance of yield to a downstream use is not discussed beyond the single-denominator rationale (2.8); agreement of the clinician reference with the registry is reported (2.3, 3.4, S13). |

continued on next page

| Item | Item (abridged) | Reported | Location / note |
| --- | --- | --- | --- |
| 7c | (E, H) Outcome definition, how predictions were calculated, date of inference for closed-source LLMs, evaluation metrics. | Yes | 2.2, 2.8, 2.9; Supplement S1 (scorer, prediction and scoring seals); all models open-weight and run locally, so no closed-source inference date applies. |
| 7d | Qualifications, instructions, demographics, and agreement of assessors where assessment is subjective. | Yes | 2.3 Clinician reference; 3.4; Supplement S13 (three physician readers, double reading, Cohen kappa, third-physician reading of disagreements); assessor demographics not given. |
| 7e | How performance was compared with other LLMs, humans, and benchmarks. | Yes | 2.3, 2.6, 2.7, 2.9 (paired patient-clustered bootstrap, McNemar); 3.2; 3.3; 3.4; Table 1. |
| **Methods: annotation** | | | |
| 8a | How text was labelled, with annotation guidelines and examples. | Yes | Registry/ADT reference derivation in 2.2; clinician re-labelling in 2.3 and S13; the labelling instructions (record format, answer formats, definitions, double reading, third-physician reading) are summarised in Supplement S15, which states that no examples were given beyond format examples. |
| 8b | Number of annotators, proportion double-annotated, inter-annotator agreement. | Yes | 2.3; 3.4; Supplement S13 (three readers; every patient read by two, 100% double-read; kappa by set, field, and pair). |
| 8c | Background and experience of annotators or characteristics of labelling models. | Yes | 2.3 (physician readers), 4.1 item 3 and S13 (physician readers and the designated third physician reader); years of experience and specialty not stated. |
| **Methods: prompting** | | | |
| 9a | Processes used during prompt design, curation, and selection. | Yes | The system prompt was reused unchanged from the earlier development system, fixed before any study-patient run, and held constant across arms and readers (S1, S11); the verbatim system prompt, user-message layout, and answer schema are in Supplement S15. |
| 9b | Data used to develop the prompts. | No | The prompt came from the earlier development system; whether it was refined on development notes is not documented. It was not tuned on the 100 study patients (Supplement S15). |
| **Methods: other** | | | |
| 10 | (SS) Preprocessing before summarization. | NA | Not a summarization task. |
| 11 | (M, D) Instruction tuning or alignment: instructions, data, interface, evaluator population. | NA | No instruction tuning or alignment performed. |
| 12 | (M, D, E) Compute or proxies (time, machines, cost, inference time, FLOPs). | Yes | 2.4 (single NVIDIA RTX 6000 Ada GPU); 2.9; 3.7 Resource use; Supplement S1, S10, S12, S14 (Table S30), S16 (amortization projection; Tables S31–S32, Figure S2). |
| 13 | Ethics committee approval and consent or waiver. | Yes | Ethics approval (Mass General Brigham IRB 2025P002507, waiver of informed consent; the three physician readers are authors); 2.10 Ethics and governance. |
| **Open science** | | | |
| 14a | Source of funding and role of funders. | Yes | Funding (none). |
| 14b | Conflicts of interest and financial disclosures. | Yes | Declaration of competing interest (none). |

continued on next page

| Item | Item (abridged) | Reported | Location / note |
| --- | --- | --- | --- |
| 14c | (H) Where the study protocol can be accessed, or that none was prepared. | Yes | H-only item. No study protocol was registered or published separately (2.9 Uncertainty); pre-specified internal run protocols are described (2.6, 2.7, S1, S11). |
| 14d | (H) Registration information, or that the study was not registered. | Yes | H-only item. The study was not registered (2.9 Uncertainty). |
| 14e | Availability of study data. | Yes | Data availability (restricted institutional data; MIMIC-IV via PhysioNet). |
| 14f | Availability of code to reproduce results. | Yes | Data availability (code, reader scripts, and scorer from the corresponding author on request; public release on acceptance). |
| **Public involvement** | | | |
| 15 | (H) Patient and public involvement, or a statement of none. | Yes | H-only item. There was no patient or public involvement (2.9 Uncertainty). |
| **Results** | | | |
| 16a | (E, H) Flow of text/EHR/patient data, numbers with and without the outcome/label. | Yes | 3.1 Cohort flow and run status (3,470 rows, 3,063 scored, 407 failures); 2.1; Table 2; Supplement S2. |
| 16b | (E, H) Characteristics overall and per split, key dates, key characteristics, sample size. | No | Sample sizes given (2.1, 2.3, S5); no patient or note characteristics and no key dates for the evaluation cohort or the development split. |
| 16c | (E, H) Comparison of clinical variables between development and evaluation data. | NA | No clinical outcome is predicted; no patient-level characteristics available for either split (4.1 item 2 notes the shared registry). |
| 16d | (E, H) Number of participants and outcome events in each analysis. | Yes | 2.1 (100 patients, 694 questions; 185 development bundles), 2.3 (30 patients, 222 questions, 210 covered), 3.1, 3.4, Tables 1–3; Supplement S3 (20 notes), S5, S13. |
| 17 | LLM performance by pre-specified metrics and/or human evaluation. | Yes | 3.2–3.8; Tables 1–3; Figures 2–3 (Figure 1 is the design schematic); Supplement S6–S14. |
| 18 | Results of any LLM updating. | NA | No LLM was updated; the relaxed-setting and BM25 arms change inference settings and input only (3.2, 3.3). |
| **Discussion** | | | |
| 19a | Overall interpretation including fairness, in the context of objectives and previous studies. | Yes | 4 Discussion; Summary table. Fairness of the comparison (CueCut developed on the same registry) is discussed; demographic fairness is not, as no subgroup data were collected. |
| 19b | Limitations and their effects on bias, statistical uncertainty, and generalizability. | Yes | 4.1 Limitations (items 1–9). |
| 19c | (E, H) Known challenges in using the data: representation, missingness, harmonization, bias. | Yes | 2.2 (registry value absent from the selected note in 3–7% of cases), 4.1 items 2–3 (reused cohort, reference standard, notes omitting the value), 4 Discussion (registry dependence). |
| 19d | (E, H) Intended use of the implementation: input, end-user, level of autonomy/human oversight. | Yes | 4 Discussion: research prototype for evaluation by informatics researchers, not intended for clinical or autonomous use without prospective validation and clinician oversight; no deployment claim (4.1 item 2). |
| 19e | (E, H) How poor-quality or unavailable input should be assessed and handled when implementing the LLM. | No | Abstention and operational-failure classes are defined (2.8, 2.5) and discussed (4), but handling at implementation is not addressed. |
| 19f | (E, H) Whether users must interact with input data or the LLM, and required expertise. | NA | No implementation or user interaction is proposed. |

continued on next page

| Item | Item (abridged) | Reported | Location / note |
| --- | --- | --- | --- |
| 19g | Next steps for future research, applicability and generalizability. | Yes | 5 Conclusions (prespecified independent evaluation); 3.7 Resource use (estimated energy, not measured); 4.1 items 1, 7; 3.8 and S3 (negative external test). |

**Abbreviations.** M = LLM methods; D = de novo LLM development; E = LLM evaluation; H = LLM evaluation in healthcare settings; C = classification; OF = outcome forecasting; QA = long-form question answering; IR = information retrieval; DG = documentation generation; SS = summarization and simplification; MT = machine translation; CABG = coronary artery bypass grafting; ADT = admission-discharge-transfer; EHR = electronic health record.
